# Analysis of UK Juvenile Dermatomyositis Cohort and Biomarker Study over 25-years reveals recent fall in time from symptom onset to diagnosis

**DOI:** 10.64898/2026.11.27.26369135

**Authors:** Aris E Syntakas, Laura Scagnellato, Qiong Wu, Dario Cancemi, Muthana Al Obaidi, Clarissa A Pilkington, Yvonne Glackin, Sue Maillard, Polly Livermore, Ovgu Kul Cinar, Sandrine Lacassagne, Elena Moraitis, Yumna Ahmed, Ruby Taylor-Gotch, Tania Amin, Binta Barra, Lucy Bailey, Kathryn Bailey, Charlene Bass-Woodcock, Chia-Ping Chou, Coziana Ciurtin, Penny Davis, Eslam Al-Abadi, Jayne M MacMahon, Ann McGovern, Danielle Miller, Hannah Peckham, Kay Starkey, Giulia C Varnier, Fionnuala K McMorrow, Sarah L Tansley, Kishore Warrier, Nia M L Evans, Claire T Deakin, Mario Cortina-Borja, Meredyth G Ll Wilkinson, Neil Martin, Liza McCann, Charalampia Papadopoulou, Lucy R Wedderburn, the Juvenile Dermatomyositis Cohort Biomarker Study & Repository (UK and Ireland)

**Affiliations:** Infection, Immunity and Inflammation Research and Teaching Department, UCL Great Ormond Street Institute of Child Health, London, UK; NIHR Biomedical Research Centre at Great Ormond Street Hospital, London, UK; Department of Rheumatology, Great Ormond Street Hospital for Children NHS Foundation Trust, London UK; Rheumatology Unit, Department of Medicine, University of Padua, Padua, Italy; Centre for Adolescent Rheumatology at UCL, UCL Hospitals and Great Ormond Street Hospital, London, UK; Department of Adolescent and Young Adult Rheumatology, University College London Hospitals NHS Trust, London, UK; Department of Paediatric Rheumatology, Leeds Children’s Hospital, Leeds, UK; Department of Paediatric Rheumatology, Nottingham Children’s Hospital, Nottingham University Hospitals NHS Trust, Nottingham, UK; Department of Paediatric Rheumatology, Southampton General Hospital, Southampton, UK; Department of Paediatric Rheumatology, Oxford University Hospitals NHS Foundation Trust, Oxford, UK; Department of Paediatrics, Bradford Royal Infirmary, Bradford, UK; Department of Ageing, Rheumatology and Regenerative Medicine, Division of Medicine, University College London, London, UK; Birmingham Women’s and Children’s Hospital NHS Foundation Trust, Birmingham, UK; Department of Paediatric Rheumatology, Addenbrooke’s Hospital, Cambridge University Hospitals NHS Foundation Trust, Cambridge, UK; Department of Paediatric Rheumatology, Royal Manchester Children’s Hospital, Manchester, UK; Department of Life Sciences, University of Bath, Bath, UK; Royal National Hospital for Rheumatic Diseases, Royal United Hospitals Bath NHS Foundation Trust, Bath, UK; School of Population Health, Faculty of Medicine and Health, University of New South Wales, Sydney, Australia; Population Policy and Practice Research & Teaching Department, UCL Great Ormond Street Institute of Child Health, London, UK; Department of Paediatric Rheumatology, Royal Hospital for Children, Glasgow, UK; Department of Paediatric Rheumatology, Alder Hey Children’s NHS Foundation Trust, Liverpool, UK

**Keywords:** Juvenile dermatomyositis, delay to diagnosis, longitudinal cohort, outcome, myositis, child

## Abstract

**Objectives:** To describe the 25-year experience of the UK Juvenile Dermatomyositis Cohort and Biomarker Study and Repository (JDCBS) and assess changes in presentation and diagnosis of children and young people (CYP) with juvenile idiopathic inflammatory myopathies (JIIM) over time.

**Methods:** Clinical, laboratory and demographic data were extracted from the JDCBS database. Diagnostic terms were harmonised into seven clinically meaningful groups. Cases were divided into an early cohort, recruited from 2000–2011, and a late cohort, recruited from 2012–2025, to assess changes over time. Myositis-specific and myositis-associated autoantibody (MSA/MAA) results were compared according to assay method.

**Results:** Of 707 CYP recruited to JDCBS, 687 with JIIM were included in this analysis. 70% were female; median age at diagnosis was 7.7 years. Comparison of early (*n=*336) and late (*n=*351) cohorts showed increased ethnic diversity over time (*p=*0.0037), reflecting changes in UK population. Time from symptom onset to diagnosis fell significantly from a median of 4 to 3 months (*p=*0.0062), with no significant differences in baseline disease severity measures. MSA/MAA testing was recorded in 680 (99%) patients. Prevalence of autoantibodies differed significantly according to assay method (*p<*0.0001).

**Conclusion:** Over 25 years, the UK JDCBS has developed into a large national JIIM research resource. Children with JIIM in the UK have experienced shorter diagnostic journeys, suggesting improved recognition and access to specialist care. MSA/MAA testing is now widely available in routine clinical care, although differences between assay methods highlight the need for standardisation.

**Key Messages:**

- In the past decade, the UK achieved shorter diagnostic journeys for children with inflammatory myopathies
- Measurement of myositis-specific autoantibodies has become routine, but prevalence of antibody positivity differs by assay
- JDCBS provides a valuable resource to advance research into JIIM mechanisms, biomarkers, treatments and outcomes.

## Introduction

The juvenile idiopathic inflammatory myopathies (JIIM) are a group of heterogeneous autoimmune conditions that target muscles resulting in weakness and damage, frequently accompanied by characteristic cutaneous manifestations [1]. Extramuscular manifestations may include arthritis, interstitial lung disease, gastrointestinal involvement, rare severe vasculopathic complications such as intestinal perforation, and cardiac involvement, including myocarditis, arrhythmias and cardiac dysfunction [1,2]. JIIM are rare conditions, with an incidence of 1.6 – 4 cases per million children per year [3]. Despite advances in treatment, JIIM remain associated with substantial morbidity, including persistent disease activity, cumulative organ damage and long-term functional impairment, with reported mortality rates from 1% to 8% across cohorts [4–6].

Historically the rarity and clinical heterogeneity of JIIM, together with small numbers of patients at individual centres presented challenges to conducting adequately powered clinical or mechanistic studies. Consequently, high-quality evidence to inform treatment protocols and understanding of long-term disease trajectories remained limited. Insufficient awareness, partly attributable to disease rarity, often led to delayed recognition of JIIM, resulting in delays to referral to specialist care and treatment, which further contributed towards poorer clinical outcomes [7–9]. In addition, there has been limited understanding of long-term outcomes and needs of patients with JIIM with persistently active disease into adulthood [9–11].

To address these challenges, a number of multicentre JIIM cohorts have been established across the world over recent decades [12–14]. Combining patient numbers across centres nationally or internationally has increased statistical power for both clinical and biological studies. Longitudinal collection of standardised clinical data with linked serial biological samples, has facilitated the understanding of underlying molecular mechanisms, definition of clinical sub-phenotypes, treatment efficacy, identification of prognostic markers, and evaluation of psychosocial burden and long-term comorbidities [11,12,15–17].

In this study we analysed the 25-year experience of the Juvenile Dermatomyositis Cohort and Biomarker Study and Repository (JDCBS), a UK-wide cohort study for JIIM, which has supported a number of research studies, as well as raising awareness for this group of rare but serious autoimmune conditions, with the ultimate goal of improving patient outcomes.

## Methods

### Juvenile Dermatomyositis Cohort and Biomarker Study and Repository

The JDCBS is a national cohort study for JIIM established in 2000. It facilitates national and international genetic, antibody, immunological, mechanistic and muscle pathology studies, *in silico* analyses such as real-world data medication effectiveness studies, as well as translational studies and clinical trials in JIIM. We have previously summarised the establishment of the network of centres, recruitment, data entry and sample biobank in the first 10 years of JDCBS [13]. JDCBS has since expanded to 18 Paediatric Rheumatology centres across the UK. The study recruits children and in some centres young people who have transitioned into adolescent services. All children and adolescents with a diagnosis of JIIM whose disease started before aged of 18 years are eligible; in patients with features of more than one connective tissue disease (CTD) they are eligible to be recruited to JDCBS where myositis is the predominant feature.

On establishment of the cohort, patients diagnosed prior to 2000 were eligible to be recruited and therefore some data were collected retrospectively. Where new centres have joined JDCBS over time, the study permits the retrospective recruitment of current cases of JIIM regardless of their date of diagnosis. Thereafter, patients are recruited as close to the timepoint of diagnosis as possible. Serial clinical data are recorded prospectively using standardised forms, and paired biospecimens (blood and in some centres muscle biopsies) are collected. Blood samples are collected to store serum, plasma, genomic DNA, peripheral blood mononuclear cells (PBMC) and recently whole blood for RNA.

Researchers wishing to collaborate with the JDCBS can apply for access to clinical data and biological samples through a standardised application process. An independent steering committee (SC) reviews and approves applications before project start. Up to the date of this analysis, the JDCBS SC had approved 72 research projects [18].

For this analysis, clinical laboratory and demographic data were extracted from the JDCBS REDCap database. The current JDCBS study forms are shown in Supplementary Figure S1. To calculate age at diagnosis and symptom onset, as diagnosis and onset dates were recorded only to the month and year, age was calculated using the first day of the respective month. Physician Global Assessment (range 0.0-10.0) and Parent Global Assessment (range 0.0-10.0) were included for assessment of overall disease severity. Childhood Myositis Assessment Scale (CMAS, score 0-52) and manual muscle testing of 8 groups (MMT8, 0-80) were included as validated tools to assess muscle strength and endurance in children with myositis [19,20]. To enable inclusion of maximal cases across the 25 years, an adapted JDCBS skin DAS (range 0-5) was calculated to quantify skin disease activity. Development and validity of this adapted score are described in detail in Supplementary Methods. The correlation of the adapted JDCBS skin DAS with the modified skin Disease Activity Score (m-skin-DAS; range 0-5) [21] using all patients for whom the two scores were available, was calculated (See Supplementary Figure S2). For assessment of functional impairment, the Childhood Health Assessment Questionnaire (CHAQ, range 0-3) was used [22].

### Database and data migration

To better support the expanding multicentre longitudinal data collection, in 2023, data from the original database were migrated to a new secure REDCap platform within the GOSH Trusted Research Environment [23] with online data entry for all contributors. The migrated dataset comprised 670 patient records and 7431 clinical forms. Alongside migration to the web platform, data collection forms were updated with the introduction of new data fields, guided by the internationally-agreed consensus set of variables [24]. Process and methods used to reach consensus on changes to the dataset, variables and collection forms are detailed in Supplementary Methods and summarised in Supplementary Tables S1-S4.

### Diagnostic harmonisation

The Bohan and Peter classification criteria [25,26] are now 50 years old and may no longer reflect the full range of conditions considered to be included in the group of conditions known as JIIM [1]. Current 2017 EULAR/ACR classification criteria [27] do not yet fully capture the range of juvenile-onset JIIM, and work is ongoing to revise these [28]. In JDCBS, diagnoses were assigned at enrolment by the local treating clinician, choosing from a range of diagnostic terms shaped over the years by changing knowledge and evidence. For this analysis, the JDCBS clinical expert group proposed a streamlined set of 7 clinically meaningful diagnostic ‘labels’ within JIIM. This was not intended to be a new classification system, but an attempt to harmonise the data from across 25 years and 18 clinical centres into meaningful groups for analysis. These terms were agreed by consensus across the JDCBS investigator group. This process took note of the treating clinician’s opinion on diagnosis, recognising that many patients with JIIM have features overlapping with other conditions, and that myositis-specific autoantibody (MSA) or myositis associated autoantibody (MAA) positivity alone does not dictate the diagnostic label in all cases [29]. New diagnostic terms which have emerged in recent years (such as immune mediated necrotising myopathy, IMNM) were adopted. Clinicians reached consensus to allow three major terms for cases of JIIM with overlap features, namely overlap with systemic sclerosis (SSc), with mixed connective tissue disease (MCTD) and with systemic lupus erythematosus (SLE).

### Myositis-specific and myositis-associated autoantibody testing

Early in the JDCBS study, before MSA and MAA testing was widely available in clinical practice, tests for MSA or MAA in JDCBS were done for research purposes. We have previously described 380 patients from JDCBS in whom MSA and MAA were tested by immunoprecipitation (IP). Where 140kDa bands were detected on IP, enzyme-linked immunosorbent (ELISA) assays for anti-nuclear matrix protein 2 (NXP2) and anti-melanoma differentiation-associated gene 5 (MDA5) antibodies were performed. When no known autoantibody was identified, but bands on IP were detected, these were labelled as unknown bands (UKB). Anti-3-hydroxy-3-methylglutaryl-coenzyme A reductase (HMGCR) ELISA was also performed. For some cases where small nuclear ribonuclear proteins were seen on IP, anti-U1RNP and/or anti-Sm antibodies were tested for by Western blotting using Hep2 cell extract as previously described [30–32]. In the past decade MSA and MAA testing has become part of routine clinical care for the majority of JIIM patients [1]. However, there is no stipulation on the testing method in the UK, nor standardization across laboratories or assays, and different hospitals use services offering different assays, which are known to have inter-laboratory variability [33]. Given the complexities associated with these results based on testing methods, MSA and MAA data were only included in this analysis where the laboratory which performed the test, and the technique used to detect MSA or MAA, were known. In cases where there was discrepancy between the results from different assays, data generated from IP was included.

### Statistical analysis

Statistical analyses were conducted using R (version 4.4.1) and RStudio (version 2025.05). Cases were divided into 2 cohorts, according to date of recruitment to JDCBS. The early cohort included cases recruited from 2000 until end 2011, while the late cohort included cases recruited from 2012 until end February 2025. Comparisons between early and late cohorts were performed using Fisher’s exact test for categorical variables and Wilcoxon rank-sum test for continuous variables. The normality of continuous variables was assessed using the Shapiro-Wilk test. To account for multiple testing, adjusted *p*-values were calculated using the Benjamini-Hochberg procedure. Comparisons with an adjusted *p*-value ≤ 0.05 were considered statistically significant. Data are presented as the count (percent, calculated using a denominator which excludes missing data) for categorical variables and the median (interquartile range, IQR) for numeric variables, unless otherwise specified. Spearman’s rank correlation coefficient was used to assess the relationship between the modified skin DAS and adapted JDCBS skin DAS. To assess whether changes in the ethnic composition of participants in JDCBS over time reflected changes in the UK population, ethnicity proportions in the early and late cohorts were compared with estimates from the Office for National Statistics (ONS) Annual Population Survey (APS) [34], as described in Supplementary Methods.

## Results

### Patients and cohort

At the time of analysis, 707 children and young people (CYP) had been recruited to JDCBS (Figure 1). After exclusion of ineligible cases (*n=*6), and those with other causes of myopathies (*n=*14), 687 patients with JIIM were included in this analysis (Figure 1, Table 1). Table 1 summarises patient demographics, diagnosis, and time from symptom onset to diagnosis for the 687 patients with JIIM. In the whole analysis, patients had a median age at diagnosis of 7.7 (IQR 5.0-11.2) years, and 70% were female. To investigate changes in presentation of cases over time, we performed sub-analysis on patients recruited in the early cohort (*n=*336) and late cohort (*n=*351). Comparison between the two cohorts revealed no differences in proportion of females (72.02% early, 68.09% late cohort *p=*0.3168), or median age at diagnosis (7.5 years early, 7.8 years late cohort, *p=*0.0967). Median age at symptom onset was older in the later cohort (*p=*0.0174). A statistically significant increase in ethnic diversity over time was observed (*p=*0.0037), where the 3 most common ethnic groups in the early cohort were white (80.06%), other ethnic group (4.76%) and Pakistani (3.87%), while in the late cohort these were white (69.23%), other ethnic group (11.68%) and Black African (5.98%). This change matches publicly available data from the ONS Annual Population Survey [34] (Supplementary Figure S3) suggesting that children recruited to JDCBS are representative of the diversity and heritage of those across the UK.

**Figure 1.**
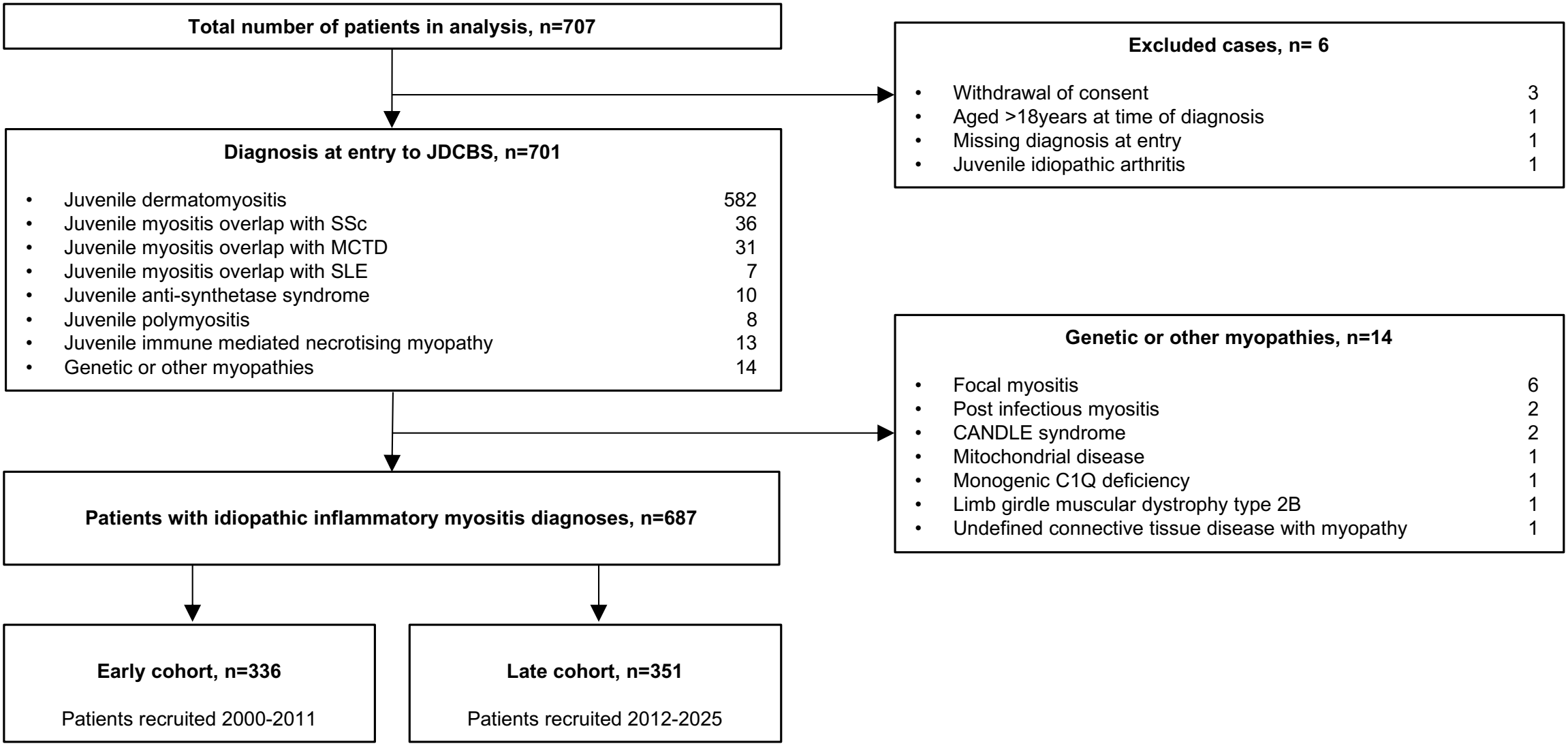
Flow chart of children included in analysis. Boxes show total number of children recruited to JDCBS since its inception in 2000 until early 2025, cases excluded, cases with juvenile idiopathic inflammatory myopathy, and cases with idiopathic inflammatory myopathy in early (recruited 2000-2011) and late (recruited 2012-2025) cohorts. JDCBS, Juvenile Dermatomyositis Cohort Biomarker Study and Repository; CANDLE, Chronic Atypical Neutrophilic Dermatosis with Lipodystrophy and Elevated temperature.

**Table 1.** Demographics, diagnoses and time to diagnosis for patients with juvenile idiopathic inflammatory myopathy recruited: comparison of early and late cohorts.

| **Characteristic** | **All JIIM patients**<br>***n* = 687** | **JIIM patients recruited 2000-2011**<br>***n* = 336** | **JIIM patients recruited 2012-2025**<br>***n* = 351** | **Adjusted *p*-value** |
|---|---|---|---|---|
| Sex, n (%)<sup>a</sup> |  |  |  |  |
| Female | 481 (70.01%) | 242 (72.02%) | 239 (68.09%) | 0.3168 |
| Male | 205 (29.84%) | 94 (27.98%) | 111 (31.62%) |  |
| Age at symptom onset, years, median (IQR)<sup>b</sup> | 7.0 (4.3-10.2) | 6.4 (3.9-9.9) | 7.3 (4.7-11.2) | **0.0174** |
| Age at diagnosis at tertiary centre, years, median (IQR)<sup>c</sup> | 7.7 (5.0-11.2) | 7.5 (4.5-10.7) | 7.8 (5.3-12.0) | 0.0967 |
| Ethnicity, n (%)<sup>d</sup> |  |  |  |  |
| White | 512 (74.53%) | 269 (80.06%) | 243 (69.23%) | **0.0037** |
| Black – Caribbean | 20 (2.91%) | 12 (3.57%) | 8 (2.28%) |  |
| Black – African | 31 (4.51%) | 10 (2.98%) | 21 (5.98%) |  |
| Black – Other | 11 (1.60%) | 5 (1.49%) | 6 (1.71%) |  |
| Indian | 21 (3.06%) | 8 (2.38%) | 13 (3.70%) |  |
| Pakistani | 20 (2.91%) | 13 (3.87%) | 7 (1.99%) |  |
| Bangladeshi | 7 (1.02%) | 3 (0.89%) | 4 (1.14%) |  |
| Chinese | 0 (0.0%) | 0 (0.0%) | 0 (0.0%) |  |
| Other ethnic group | 57 (8.30%) | 16 (4.76%) | 41 (11.68%) |  |
| Not stated | 6 (0.87%) | 0 (0.0%) | 6 (1.71%) |  |
| Diagnosis, n (%) |  |  |  |  |
| Juvenile dermatomyositis | 582 (84.72%) | 279 (83.04%) | 303 (86.32%) | 0.3168 |
| Juvenile myositis overlap with SSc | 36 (5.24%) | 18 (5.36%) | 18 (5.13%) |  |
| Juvenile myositis overlap with MCTD | 31 (4.51%) | 20 (5.95%) | 11 (3.13%) |  |
| Juvenile myositis overlap with SLE | 7 (1.02%) | 4 (1.19%) | 3 (0.85%) |  |
| Juvenile anti-synthetase syndrome | 10 (1.45%) | 5 (1.49%) | 5 (1.42%) |  |
| Juvenile polymyositis | 8 (1.16%) | 6 (1.79%) | 2 (0.57%) |  |
| Juvenile immune mediated necrotising myopathy | 13 (1.89%) | 4 (1.19%) | 9 (2.56%) |  |
| Time from symptom onset to diagnosis date in months, median (IQR)<sup>e</sup> | 3.0 (2.0-7.75) | 4.0 (2.0-10.0) | 3.0 (1.0-7.0) | **0.0062** |

Comparisons between the 2000–2011 and 2012–2025 cohorts were performed using Fisher’s exact test for categorical variables and the Wilcoxon rank-sum test for continuous variables. The distribution of continuous variables was assessed using the Shapiro–Wilk test. To account for multiple testing, adjusted *p*-values were calculated using the Benjamini-Hochberg procedure. Degree of missing data, n (%): <sup>a</sup> Sex: 1 (0.28%) missing from 2012-2025 cohort; <sup>b</sup>Age at symptom onset: 5 (1.49%) missing from 2000-2011 cohort, 12 (3.42%) missing from 2012-2025 cohort; <sup>c</sup>Age at diagnosis: 5 (1.49%) missing from 2000-2011 cohort, 9 (2.56%) missing from 2012-2025 cohort; <sup>d</sup>Ethnicity: 2 (0.57%) missing from 2012-2025 cohort; <sup>e</sup>Time to diagnosis: 7 (2.08%) missing from 2000-2011 cohort, 14 (3.99%) missing from 2012-2025 cohort.
JIIM, juvenile idiopathic inflammatory myopathy; IQR, interquartile range. SSC, systemic sclerosis; mixed connective tissue disease, MCTD; systemic lupus erythematosus SLE.

As expected, most patients in both the early and late cohort had a diagnosis of JDM (Table 1). There was no significant difference between the cohorts in the proportions of cases in myositis subtype (*p=*0.3168). Cases with features of overlap, or those with features suggestive of JIMNM or anti-synthetase syndrome (JASynS) were carefully considered across the whole JDCBS cohort, leading to reassignment of some diagnoses and harmonisation of terms. This is shown in Figure 2A for the whole cohort and 2B for 85 cases showing features of overlap. Three cases previously labelled as JPM were relabelled JIMNM since they had a clinical picture consistent with IMNM and were positive for anti-SRP or anti-HMGCR antibodies. However, not all anti-SRP positive cases were assigned the diagnosis JIMNM: in two cases, clinical presentation was deemed consistent with classic JDM. One case with combined positivity for anti-NXP2 and anti-PL7 was not re-allocated to the JASynS category because clinical features remained characteristic of classic JDM. Patients presenting with myositis alongside features of another CTD were grouped under three diagnostic groups to capture ‘overlap’ (Figure 2B, right hand side): juvenile myositis overlap with SSc (36 patients), juvenile myositis overlap with MCTD (31 patients), and juvenile myositis overlap with SLE (7 cases).

**Figure 2.**
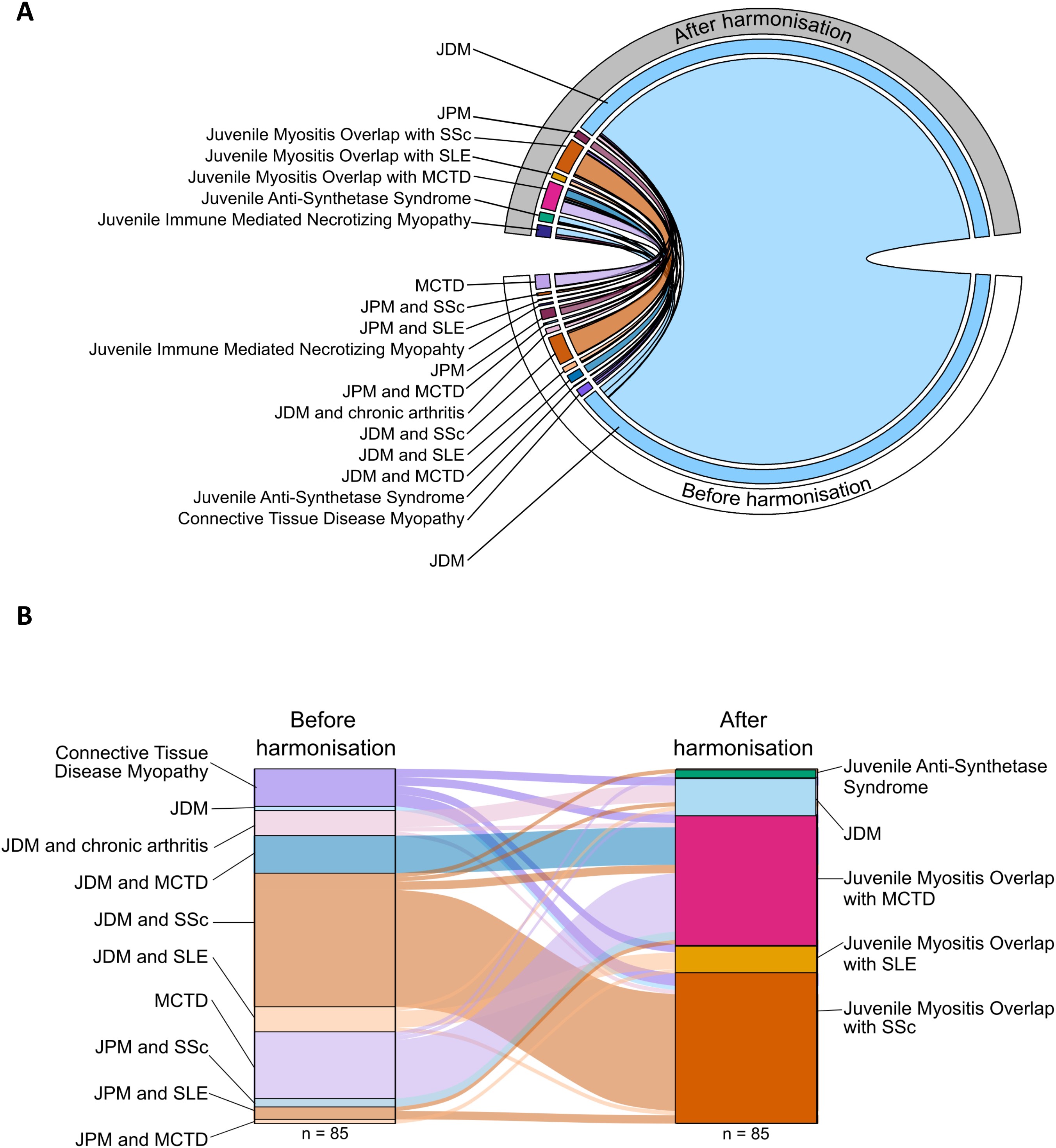
Diagnostic harmonisation within the JDCBS. **(A)** Circular Sankey plot showing redistribution of the diagnoses of children with juvenile idiopathic inflammatory myopathies. 14 different diagnostic labels derived from initial data extraction were rationalised into 7 clinically meaningful groups of juvenile idiopathic inflammatory myopathies. The majority of initial diagnoses (584 cases, 85.01%) did not change. Some cases were reallocated, after a case-by-case discussion with the treating clinician. Lower part of plot, white arc, represents diagnoses before the revision process (Before harmonisation); upper part of plot, grey arc represents diagnoses after the revision process (After harmonisation). (**B)** Sankey plot illustrating how 85 patients with various diagnostic labels prior to harmonisation of were re-organised into JDM, juvenile myositis overlap with MCTD, juvenile myositis overlap with SSc, juvenile myositis overlap with SLE, and JASynS. JDM, Juvenile Dermatomyositis; JPM, Juvenile Polymyositis; SSc, Systemic Sclerosis; MCTD, Mixed Connective Tissue Disease; SLE, Systemic Lupus Erythematosus; JASynS juvenile anti-synthetase syndrome.

### Reduction in time from symptom onset to diagnosis in recent years

Analysis of the time from reported symptom onset to diagnosis across the two cohorts revealed a statistically significant reduction in time to diagnosis over time (median 4 months in the early cohort, 3 months in late cohort, *p=*0.0062). We next examined if there had been a change in baseline disease severity from early to late cohorts, by comparing only prospectively-recruited patients, defined as less than 6 months between diagnosis and recruitment to JDCBS (median 23 days, IQR 11 – 45 days). Given the use of the adapted JDCBS skin DAS as a measure of baseline cutaneous disease activity, we first assessed its correlation with the established m-skin-DAS in patients for whom both scores could be calculated. In the 194 prospectively recruited patients for whom both skin scores were available, the adapted JDCBS skin DAS showed a strong correlation with the modified skin DAS (Spearman’s *r=*0.8992, *p<*0.001; Supplementary Figure S2). Prospectively-recruited patients comprised 195 of 336 (58%) patients in the early cohort and 278 of 351 (79%) patients in the late cohort. No statistically significant difference was seen between the two cohorts in median baseline values of physician global assessment, CMAS, MMT8, CK, adapted JDCBS skin DAS, CHAQ, or parent global assessment (Table 2).

**Table 2.** Baseline clinical disease measures at time of diagnosis for patients with juvenile idiopathic inflammatory myopathy recruited prospectively into the study: comparison of early and late cohorts.

| **Characteristic** | **All JIIM patients**<br>***n* = 473** | **JIIM patients prospectively recruited 2000-2011**<br>***n* = 195** | **JIIM patients prospectively recruited 2012-2025**<br>***n* = 278** | **Adjusted *p*-value** |
|---|---|---|---|---|
| Physician global assessment, median (IQR)<sup>a</sup> | 5.0 (2.6-7.0) | 5.0 (3.0-7.0) | 4.9 (2.5-7.0) | 0.3396 |
| CMAS,<br>median (IQR)<sup>b</sup> | 33 (16-44) | 33 (18-45) | 33 (15-43) | 0.3396 |
| MMT8,<br>median (IQR)<sup>c</sup> | 54 (40-67) | 58 (41.5-76) | 53 (40-64) | 0.1754 |
| Serum CK, U/L<br>median (IQR)<sup>d</sup> | 199 (72.5-1305.5) | 139 (69.5-1113.5) | 232 (76-1495) | 0.3026 |
| Adapted JDCBS skin DAS, median (IQR)<sup>e</sup> | 4 (2-5) | 4.5 (3-5) | 4 (2-5) | 0.1754 |
| CHAQ,<br>median (IQR)<sup>f</sup> | 1.4 (0.6-2.1) | 1.4 (0.69-2.3) | 1.5 (0.6-2.0) | 0.6073 |
| Parent global assessment<br>median (IQR)<sup>g</sup> | 5.0 (2.0-6.7) | 3.9 (1.9-6.0) | 5.0 (2.2-7.0) | 0.2003 |

Analysis performed on only those patients with IIM recruited into the study within 6 months of diagnosis at tertiary centre. Comparisons between the 2000–2011 and 2012–2025 cohorts were performed using the Wilcoxon rank-sum test. To account for multiple testing, adjusted *p*-values were calculated using the Benjamini-Hochberg procedure.
Degree of missing data, n (%): <sup>a</sup> PGA: 67 (34.36%) missing from 2000-2011 cohort, 100 (35.97%) missing from 2012-2025 cohort; <sup>b</sup>CMAS: 86 (44.10%) missing from 2000-2011 cohort, 85 (30.58%) missing from 2012-2025 cohort; <sup>c</sup>MMT8: 108 (55.38%) missing from 2000-2011 cohort, 116 (41.73%) missing from 2012-2025 cohort.; <sup>d</sup>CK: 84 (43.08%) missing from 2000-2011 cohort, 117 (42.09%) missing from 2012-2025 cohort; <sup>e</sup>JDCBS skin score:115 (58.97%) missing from 2000-2011 cohort, 118 (42.45%) missing from 2012-2025 cohort; <sup>f</sup>CHAQ:120 (61.54%) missing from 2000-2011 cohort, 185 (66.55%) missing from 2012-2025 cohort; <sup>g</sup>Parent global 127 (65.13%) missing from 2000-2011 cohort, 183 (65.83%) missing from 2012-2025 cohort.
JIIM, juvenile idiopathic inflammatory myopathy; IQR, interquartile range; CMAS, childhood myositis assessment scale; DAS, disease activity score; CHAQ, childhood health assessment questionnaire.

### Myositis specific and associated antibodies in the cohort

Across JDCBS, 680 patients (98.98%) had a record of having had testing for MSA/MAA: 599 had complete results recorded. MSA and MAA detected in these cases are shown in Tables 3 and 4, respectively. Results were categorised by assay type: immune precipitation or line blot. As expected, prevalence of specific MSA differed significantly (Chi-squared test; *p<*0.0001) according to assay method, confirming previous demonstrations that some MSA are systematically under or over-detected by some assays [33,35]. Thus, anti-TIF1g and NXP2 were detected in a higher percentage of patients tested by IP compared to laboratories using line blot assays (Table 3). In contrast, IP assay detected anti-MDA5 in a lower percentage of patients compared to line blot. It should be noted that new MSAs have been identified since inception of the JDCBS cohort study, and testing for these (including anti-SRP and HMGCR) was therefore likely performed only on patients diagnosed at later timepoints. Therefore, a limitation of our data remains that the true denominator for each assay in each cohort is not known for all MSA or MAA tested. Furthermore, some recently discovered autoantibodies (anti-CCAR1, anti-Sp4 and anti-CN1a) are not reported here since they have only been tested in small numbers of patients in research work within JDCBS and are not routinely available as yet [36,37].

**Table 3.** Frequency of myositis-specific autoantibodies in those patients with juvenile idiopathic inflammatory myopathy who had MSA testing performed.

| **Autoantibody** | **Tested at University of Bath Serology Service<sup>b</sup>**<br>***n* = 439** | **Tested at other laboratory<sup>c</sup>**<br>***n* = 160** |
|---|---|---|
| TIF1g | 79 (17.99%) | 16 (10.00%) |
| NXP2 | 69 (15.71%) | 16 (10.00%) |
| MDA5 | 32 (7.29%) | 25 (15.63%) |
| Mi2 | 18 (4.10%) | 10 (6.25%) |
| SAE | 3 (0.68%) | 2 (1.25%) |
| ASynAbs |  |  |
| Jo-1 | 3 (0.68%) | 1 (0.63%) |
| PL-7 | 1 (0.23%) | 2 (1.25%) |
| PL-12 | 3 (0.68%) | 0 (0.00%) |
| EJ | 0 (0.00%) | 0 (0.00%) |
| KS | 0 (0.00%) | N/A |
| OJ | 0 (0.00%) | 1 (0.63%) |
| Ha | 0 (0.00%) | N/A |
| Zo | 0 (0.00%) | N/A |
| SRP | 9 (2.05%) | 2 (1.25%) |
| HMGCR | 4 (0.91%) | N/A |
| Unknown bands (UKB) | 87 (19.82%) | N/A |
| No Known MSA<sup>d</sup> | 219 (49.89%) | 87 (54.38%) |
| No MSA, no UKB | 140 |  |
| No MSA, with UKB | 79 |  |
| Dual MSA | 1 NXP2 + Mi2 | 1 NXP2 + PL-7<br>1 TIF1g + Jo-1 |

<sup>a</sup>Of 687 patients, 7 (1.02%) patients had no record of autoantibody testing. 81 (11.79%) had missing completed results. Among the 87 patients tested by IP who had UKB, 8 also had a known MSA. For the 3 patients with more than 1 myositis-specific antibody detected, these are counted both in the single MSA category and the dual category. <sup>b</sup>Immunoprecipitation (IP) performed on all samples followed by ELISA testing as described [30]. <sup>c</sup>The most commonly used technique in these laboratories is line blot. <sup>d</sup>Myositis-specific and myositis-associated autoantibody combinations for all patients tested at the University of Bath Serology Service are shown in Supplementary Figure S4.
MSA, myositis specific antibodies; TIF1g, transcriptional intermediary factor 1 gamma; NXP2, nuclear matrix protein 2; MDA5, melanoma differentiation-associated gene 5; SAE, small ubiquitin-like modifier activating enzyme; ASA, Anti-aminoacyl-tRNA synthetase antibodies; SRP, signal recognition particle; HMGCR, 3-hydroxy-3-methylglutaryl-coenzyme A reductase; UKB unknown bands.

**Table 4.** Frequency of myositis-associated and CTD-associated autoantibodies in those patients with juvenile idiopathic inflammatory myopathy who had MAA testing^a^.

| **Autoantibody** | **Tested at University of Bath Serology Service<sup>b</sup>**<br>***n* = 439** | **Tested at other laboratory<sup>c</sup>**<br>***n* = 160** |
|---|---|---|
| Ro52 | 2 (0.46%)<sup>d</sup> | 16 (10.00%) |
| Ro60 | 2 (0.46%) | 1 (0.63%) |
| U1RNP | 14 (3.19%) | 3 (1.88%) |
| U3RNP | 3 (0.68%) | 0 (0.00%) |
| Scl70 | 1 (0.28%) | 2 (1.25%) |
| PmScl | 26 (5.92%) | 16 (10.00%) |
| Ku | 1 (0.28%) | 4 (2.50%) |
| No Known MAA | 390 (88.84%) | 122 (76.25%) |

<sup>a</sup>Of 687 patients, 7 (1.02%) patients had no record of autoantibody testing. 81 (11.79%) had missing completed results. <sup>b</sup>Immunoprecipitation (IP) performed on all samples followed by ELISA testing as described [30]. <sup>c</sup>The most commonly used technique in these laboratories is line blot. <sup>d</sup> In University of Bath serology service, for 2 individual cases Ro52 was confirmed by line blot. MAA, myositis associated antibodies; U1RNP, U1 ribonucleoprotein; U3RNP, U3 ribonucleoprotein;

In general, MSA were seen in isolation or in combination with MAA, while MAA were found in isolation or in combination with another MAA. There were 3 patients with dual MSA: NXP2 with Mi2, NXP2 with anti-threonyl-tRNA synthetase (PL-7), TIF1g with anti-histidyl-tRNA synthetase (Jo-1). Autoantibody combinations among patients tested at the University of Bath Serology Service, where all samples underwent immunoprecipitation, are shown in Supplementary Figure S4. Together these data reflect changes in practice over 25 years across the UK and suggest improved recognition leading to shorter delay to diagnosis as well as wide uptake of routine clinical testing for MSA and MAA across centres providing specialist care for CYP with JIIM.

## Discussion

The UK JDCBS has been recruiting children and young people with JIIM for 25 years. In that time standardised monitoring treatment, and outcome for those with JIIM has improved significantly; in parallel JDCBS has grown, with the number of contributing centres rising to 18 centres. At the time of data cut-off for analysis, 707 CYP had been recruited. Combined with co-collection of serial bio-samples, this cohort provides a highly valuable resource for research to advance the understanding of mechanisms, genetics, biomarkers and novel treatment targets for JIIM, as well as treatment effectiveness, prognostic and outcome studies, and work to understand the psychosocial burden of JIIM [18]. JDCBS has supported 72 specific projects to date. The UK community of clinicians and researchers have come together around the JDCBS for mutual learning, sharing of ideas and training and as a platform to enable many embedded studies.

In this analysis we present data on 687 patients, focusing on the time of diagnosis. Overall features and distribution of disease at presentation parallel those of recently reported similar cohorts, including the US *n=*119 [14] and Spanish registries *n=*116 [38], with the majority of patients having a diagnosis of JDM. Given the lack of international consensus on what constitutes ‘overlap’ in JIIM we opted to use a harmonised set of diagnostic terms for this study. This will enable future comparison of the biology, clinical features and outcomes in these groups. It is important to recognise that within comparable registries, cases with features of overlap may have been included simply as part of the spectrum of JDM. This will be important to consider in future to compare data and for inclusion in trials and downstream access to medications.

We compared patients recruited in the first 11 years of the study (since we last published characteristics of this cohort [13]), with those recruited 2012 onwards. This revealed that time from symptom onset to diagnosis has fallen over these 25 years, suggesting that children with JIIM are reaching specialist care more rapidly in the current era than previously. Since diagnosis date is not always concurrent with date of recruitment into the study, to compare severity of presenting clinical features in the two timeframes we considered only those recruited prospectively. This suggested no change in core features (skin, muscle overall global assessment) in baseline characteristics over time. A major change has been increased availability of testing for MSA and MAA as part of routine clinical care. We and others have shown these to be important biomarkers, for prediction of clinical features, prognosis and guiding management of care [1,30,39,40]. This is a positive development but also brought challenges to data interpretation within JDCBS. While the majority of early MSA/MAA testing were generated from one laboratory, where IP (and ELISA where needed) are used, more recent results are predominantly from line-blot assays. Confirming previously published reports, when divided by assay type, our data reveal differences in apparent prevalence of the common MSA in JIIM. Since concerns about possible false positive and false negative results continue, our data again provide urgent evidence of the need for standardisation of MSA testing across the UK and beyond [33,35].

Our study has several limitations. Firstly, like other real-world data cohort studies, the JDCBS has significant missing data, and rates of missing data are not evenly distributed across centres or across fields. Secondly after careful consideration in 2023 we opted to migrate a legacy data set into our new platform, where we had revised and updated the data collected. This means that some measures can only be analysed in data entered since 2023. A further limitation is our limited ability to assess long term outcomes due to the challenges in the UK NHS of transferring study collection in paediatric registries into young adult care. A recent survey of young adults living with childhood-onset arthritis demonstrated that a majority of patients with chronic rheumatic conditions would favour long-term data to be collected well into their adult life, yet this remains a challenge due to barriers intrinsic to the organisation of health care [41].

Here we have presented summary features of disease at the time of diagnosis with childhood onset IIM: studies to assess the association of specific clinical features, MSA/MAA or biomarker signatures with disease trajectory and outcomes are ongoing within the JDCBS. Our data indicate that the time from symptom onset to reaching a clear diagnosis and specialist care has fallen in the last 2 decades in the UK. The JDCBS remains a valuable resource available to clinicians, researchers and commercial organisations in the UK and beyond wishing to better define the pathogenesis, disease course, treatment targets and response in JIIM, and so to improve the lives of children and young people with juvenile onset myositis, and their families.

## Acknowledgements

The Juvenile Dermatomyositis Cohort Biomarker Study & Repository (JDCBS) would like to thank all of the patients and their families who contributed to the JDCBS research study. We thank all local research coordinators and principal investigators who have made this research possible. Clinical, research and administrative contributors to JDCBS members were as follows:

Dr Kate Armon, and Ms Louise Coke, Ms Julie Cook, Ms Amy Nichols, Ms Vanja Briggs and Ms Emily Tropman (Norfolk and Norwich University Hospitals);Dr Liza McCann, Mr Ian Roberts, Dr Eileen Baildam, Ms Louise Hanna, Ms Olivia Lloyd, Susan Wadeson, Ms Michelle Andrews, Mrs Jane Roach, Ms Katie Campbell, Ms Eleanor Taylor-Barr and Dr Beverley Almeida (The Royal Liverpool Children’s Hospital, Alder Hey, Liverpool); Dr Phil Riley, Ms Ann McGovern, Ms Verna Cuthbert, Ms Precious Iheke, Dr Emily Willis, Mr Jonathan Riemer and Ms Kay Starkey (Royal Manchester Children’s Hospital, Manchester); Dr Clive Ryder, Ms Janis Scott, Ms Beverley Thomas, Professor Taunton Southwood, Dr Eslam Al-Abadi, Dr Penny Davis, Mr George Preece and Ms Ruth Howman (Birmingham Children’s Hospital, Birmingham); Dr Sue Wyatt, Mrs Gillian Jackson, Dr Mark Wood, Dr Tania Amin, Dr Vanessa VanRooyen, Ms Deborah Burton, Ms Louise Turner, Ms Heather Rostron, Ms Sarah Hanson and Ms Neeley Clifford (Leeds General Infirmary, Leeds); Dr Joyce Davidson, Dr Janet Gardner-Medwin, Dr Neil Martin, Ms Sue Ferguson, Ms Liz Waxman and Mr Michael Browne, Ms Roisin Boyle, Ms Emily Blyth, Ms Susanne Cathcart, Dr Kirsty Mclellan, Dr Jaclyn Keightley, Ms Gillian Thomson, Ms Caroline Grant, Dr Jo Walsh, Dr Manil Valiyanakath, Dr Kirsten Furley and Ms Ingrid Macnab (The Royal Hospital for Sick Children, Yorkhill, Glasgow); Dr Mark Friswell, Professor Helen Foster, Ms Alison Swift, Dr Sharmila Jandial, Ms Vicky Stevenson, Ms Debbie Wade, Dr Ethan Sen, Dr Eve Smith, Ms Lisa Qiao, Mr Stuart Watson and Ms Claire Duong, Dr Stephen Crulley, Mr Andrew Davies, Miss Caroline Miller, Ms Lynne Bell, Dr Flora McErlane, Dr Sunil Sampath, Dr Josh Bennett, Mrs Sharon King, Mr Christopher Long and Ms Lesley Brindley (Great North Children’s Hospital, Newcastle); Dr Helen Venning, Dr Satyapal Rangaraj, Mrs Elizabeth Stretton, Ms Mary Jordan, Dr Ellen Mosley, Ms Anna Frost, Ms Lindsay Crate, Dr Kishore Warrier, Ms Stefanie Stafford, Mrs Brogan Wrest, Ms Chia-Ping Chou, Mr Paul Pryce and Ms Binta Barra (Queens Medical Centre, Nottingham); Professor Lucy Wedderburn, Dr Clarissa Pilkington, Dr Nathan Hasson, Dr Muthana Al-Obaidi, Dr Giulia Varnier, Dr Sandrine Lacassagne, Mrs Sue Maillard, Mrs Lauren Stone, Ms Elizabeth Halkon, Ms Virginia Brown, Ms Audrey Juggins, Dr Sally Smith, Ms Sian Lunt, Ms Elli Enayat, Ms Hemlata Varsani, Ms Laura Kassoumeri, Miss Laura Beard, Ms Katie Arnold, Mrs Yvonne Glackin, Ms Stephanie Simou, Dr Kiran Nistala, Dr Raquel Marques, Dr Claire Deakin, Dr Parichat Khaosut, Ms Stefanie Dowle, Dr Charalampia Papadopoulou, Dr Shireena Yasin, Dr Christina Boros, Dr Meredyth Wilkinson, Dr Chris Piper, Ms Cerise Johnson-Moore, Ms Lucy Marshall, Ms Kathryn O’Brien, Ms Emily Robinson, Mr Dominic Igbelina, Dr Polly Livermore, Dr Socrates Varakliotis, Ms Rosie Hamilton, Ms Lucy Nguyen, Mr Dario Cancemi, Dr Ovgu Kul Cinar, Dr Elena Moraitis, Ms Serena Cruickshank-Hull, Ms Klaudia Kupiec, Dr Hannah Peckham, Dr Qiong Wu, Dr Melissa Kartawinata, Ms Bethany Jebson, Ms Nia Evans, Mr Chadwick Pils, Ms Persephone Jenkins, Dr Afroditi Barmpakou, Dr Ali Mulla Issa, Dr Senne Cuyx, Dr Ryan Lethem, Dr Nagesha Muniyappa, Dr Zahoor Khan, Dr Mashal Shamsuddin, Dr Chenqu Suo, Dr Mariyah Albrahim, Dr Nkechi Maduaka, Dr Lilase Hakoun, Dr Samantha Cooray, Mr Aris Syntakas, Dr Rebecca Dancey, Mr Arlan Abzhanov, Dr Laura Scagnellato and Dr Hana Zeric (Great Ormond Street Hospital, London); Dr Kevin Murray (Princess Margaret Hospital, Perth, Western Australia); Dr Coziana Ciurtin, Dr John Ioannou, Mrs Caitlin Clifford, Ms Linda Suffield, Ms Maryam Butt, Ms Sydnee Pope, Ms Ruby Taylor-Gotch, Ms Yumna Ahmed, Dr Maria Leandro and Ms Laura Hennelly (University College London Hospital, London); Ms Helen Lee, Ms Sam Leach, Ms Helen Smith, Dr Anne-Marie McMahon, Ms Heather Chisem, Ms Jeanette Hall, Ms Lizzie Deugo and Ms Amy Huffenberger (Sheffield’s Children’s Hospital, Sheffield); Dr Nick Wilkinson, Ms Emma Inness, Ms Eunice Kendall, Mr David Mayers, Ms Ruth Etherton, Ms Danielle Miller, Dr Akhila Kavirayani, Dr Ankita Singh and Dr Kathryn Bailey (Oxford University Hospitals, Oxford); Dr Jacqui Clinch, Ms Natalie Fineman, Ms Helen Pluess-Hall, Ms Suzanne Sketchley, Ms Melanie Marsh, Ms Anna Fry, Ms Maisy Dawkins-Lloyd, Ms Mashal Asif, Ms Gigi Leung and Mr Alexander Smith (Bristol Royal Hospital for Children, Bristol); Margaret Connon, Dr Gulshan Malik and Ms Lindsay Vallance (Royal Aberdeen Children’s Hospital); Dr Kirsty Haslam, Ms Charlene Bass-Woodcock, Ms Trudy Booth, and Ms Louise Akeroyd (Bradford Teaching Hospitals); Dr Alice Leahy, Amy Collier, Rebecca Cutts, Emma Macleod, Dr Hans De Graaf, Dr Brian Davidson, Sarah Hartfree, Ms Elizabeth Fofana, Ms Lorena Caruana, Dr Kerstin Nott, Ms Ellen Lacey, Dr Katie Mageean and Ms Lucy Bailey (University Hospital Southampton); Dr Catriona Anderson (Royal Hospital for Children and Young People, Edinburgh); Dr Jayne MacMahon and Dr Peter Bale (Cambridge University Hospitals); Prof Mario Cortina-Borja (UCL GOS Institute of Child Health, London); Dr Sarah Tansley and Dr Fionnuala McMorrow (University of Bath, Bath); and all the Children, Young people and their families who have contributed to this research.

## Data availability statement

Access to the data may be requested through the JDCBS, subject to review and approval by the JDCBS Steering Committee. Further information on the application process is available at: https://juveniledermatomyositis.org.uk/applying-to-use-the-jdcbs-data-biobank/

