## Supplementary Methods for "Analysis of UK Juvenile Dermatomyositis Cohort and Biomarker Study over 25-years reveals recent fall in time from symptom onset to diagnosis"

**Calculation and validation of the adapted JDCBS skin DAS**

For this analysis, use of the modified Skin Disease Activity Score (m-skin-DAS) tool as defined by Lam et al [1] was limited by substantial and non-random missing data for several of its component variables. Five components, namely malar or facial erythema, linear extensor erythema, V sign, shawl sign, and extensive cutaneous erythema, were only recorded in the JDCBS from 2010 onwards and were therefore disproportionately missing in the early cohort. To improve data completeness while retaining clinically relevant cutaneous features, an adapted JDCBS skin DAS was developed for this analysis only, using those variables with ≤50% missing data across both the early and late cohorts.

The adapted JDCBS skin DAS comprised five clinical features: Gottron’s papules or Gottron’s sign, heliotrope rash, periungual capillary loop changes, periungual erythema, and non-sun-exposed erythema. Gottron’s papules/sign, heliotrope rash, and periungual capillary loop changes were each assigned 1 point when present and 0 points when absent, yielding a subtotal of 0–3 points. Periungual erythema and non-sun-exposed erythema were considered jointly and assigned 2 points if either or both were present and 0 points if both were absent. The resulting adapted JDCBS skin DAS for this analysis ranged from 0 to 5, with higher scores indicating greater cutaneous involvement. The score was calculated only when all five component variables were available; if any component was unavailable, the adapted JDCBS skin DAS was considered missing. As detailed in the main manuscript the adapted JDCBS skin DAS score showed strong correlation with the modified skin DAS (Spearman’s *r=*0.8992, *p<*0.001) when analysed in 194 prospectively-recruited patients for whom both skin scores were available (Supplementary Figure S2). Of note this score was adopted only for this analysis, to enable maximal use of data from across 25 years: going forward JDCBS studies will report using internationally validated skin tools (including the CAT) wherever possible.

**JDCBS data base mapping and migration**

Database mapping and migration:

The JDCBS database in use until March 2023 used aged technology which no longer met the needs of the study. REDCap is a secure web application for hosting online databases, able to support online longitudinal data capture for multi-centre research studies. Through data migration into the REDCap platform, we aimed to build and deliver a future-proofed environment and migrate the large JDCBS dataset. This provided an opportunity to review data fields, incorporate items agreed following the publication of the international data set for use in JDM [2] and ensure alignment with other myositis registries to optimise opportunities for future data sharing and collaboration. Fields were compared across other initiatives collecting data on JIIM including Euromyositis (juvenile and adult) and CARRA JDM Registries

Work started by defining the fields, variable definitions and structure of the database to be hosted in the REDCap platform. Data items were listed [by LMcC] as those:

[A] new items in the consensus dataset, not in JDCBS,

[B] items in JDCBS not in consensus dataset,

[C] items in both datasets but with significant differences in the way that they are described / presented,

[D] items in both datasets presented in identical / almost identical ways (or easily changed / interpreted).

Data fields in the old JDCBS database were analysed [CD, CJM, LMcC] for missingness and numbers / percentage answered as item present, ease of completion, clarity of data obtained and whether variables had been used in previous JDCBS analyses / projects linked to the JDCBS. A multi-disciplinary JDCBS expert group (LMcC, CPa, CPi, LRW, SM, PL, TA, CD, NM, ST, CJM) were tasked with reaching consensus agreement on which items to omit from the new JDCBS database and provisional mapping of old and new items. Work was carried out during face-to-face and virtual consensus meetings to refine and define each field. Some fields that were poorly completed or had never been incorporated into an analysis were removed from the new dataset; others were updated, modified or collated into groups. Specific clinical tools (including new ACR/EULAR criteria, modified skin-DAS and CAT skin assessment tool) [1, 3-4] were added, as well as measures of damage attributed to disease (or medication) following the Myositis Damage Index (MDI). The old JDCBS Form 1 was modified in a new Form A limited to diagnostic and demographic data, with more information incorporated into muscle biopsy and MRI data sections in line with internationally agreed work [5-6]. MSA/MAA fields were expanded to include information on assay techniques and where the sample was analysed (when known).

A pragmatic decision was made by consensus where items had high levels of missingness or low frequency rates for a positive response on interrogation of data collection over the preceding 18 years. Clinical history items (previously in old database baseline form 1) were moved to a new Form B to be completed at baseline and every visit. Some items, captured in the old form 2, but thought to represent damage from disease or medication (such as cataract) were moved to the new damage form only (form C, completed at baseline and annually).

Minor changes in terms were made where appropriate to be more specific – for example, ‘rash’ was changed to ‘typical skin features of JDM’ and ‘dysphagia’ or ‘abdominal pain’ changed to ‘dysphagia due to myositis’ and ‘abdominal pain due to myositis.’ Family history was made more specific to myositis or autoimmune disease. Examination findings were updated to be more expansive where appropriate, especially in the cutaneous section, to include all items (and be able to score) the abbreviated-CAT and modified skin-DAS. Additional items for myositis overlap were added, including the presence of overlap features and if present, if this was thought to be scleroderma (systemic sclerosis) or lupus overlap or mixed connective tissue disease. In addition to Raynaud’s (also present in old database) and additional question was added about the presence of sclerodactyly.

Systems and signs of JIIM were categorised into clear domains (following the domain format for MDAAT and the consensus dataset) [2, 7] and for each domain, physician visual analogue scales (VAS, 0-10cm) were added in line with this, so that disease activity (improvement / worsening) specific to disease domains could be assessed longitudinally. The investigation section was revised to limit to investigations specifically relevant to myositis with removal of items felt to be less important (Table S3) to enhance completion rates. Immunological investigations including antibodies were moved to Form A only.

Medication fields were updated, made more specific to myositis (with removal of items including folic acid, NSAIDs and calcium / vitamin D supplements – all with high frequency of missing data), and more detailed fields for myositis-specific medications (start and stop date, reason for discontinuation and adverse events sections). The adherence section was modified to separate adherence to medication and to physiotherapy (PT) / occupational therapy (OT) exercises. Representation of PT / OT in the database was enhanced to include whether the patient was doing a regular exercise regime prescribed by a healthcare professional (HCP), aimed at improving [A] range or movement and/or [B] muscle strength.

All proposed changes were fully discussed with Principal Investigators, clinical teams and research personnel at the JDCBS 2019 annual research day and by subsequent e-mail communication, allowing opportunity to comment. A full appendix of definitions was written to ensure clarity of data collection.

Detailed mapping was carried out for each item (LMcC and CD, agreed by the expert team and wider group). For example, cutaneous items are much more detailed in the new database. For mapping purposes, a survey of principle investigators determined that when ‘rash’ was ticked in the old database under examination, this tended to indicate dermatomyositis-specific rashes (Gottron’s / heliotrope). Specific mapping rules were agreed by consensus. For example, ‘joint swelling’ in the old database was mapped to ‘arthritis due to myositis’ in the new database if there was the presence of joint pain +/- joint stiffness AND presence of arthritis on examination sections, but not if joint pain / joint stiffness were ticked without presence of arthritis confirmed in the examination section. Chest pain was only counted as cardiovascular involvement when additional features (ECG / ECHO abnormalities) were also present. In this way, rules were created for each item to facilitate data migration, whilst not losing data collected on the old database.

Key steps to deliver the REDCap interface and migrate the data were then:

1. Agreement of data elements to be included, dropped or added, compared to the legacy dataset as described above and in Supplementary Tables S1-S4.

2. Design of study forms and fields within REDCap. Functionality of the new REDCap data entry system related to data entry was enhanced so that the diagnosis of definite / probable or possible JIIM defined by EULAR/ACR and by Bohan and Peter could be auto-calculated when data are entered electronically, and CAT and modified skin-DAS scores auto-calculated from data entered. For muscle strength, HCP have the option to enter each muscle group score for MMT-8 or CMAS, with auto-calculation providing a final score, or to enter to overall score when data are recorded in hospital electronic records or paper forms.

3. Testing new forms both in the REDCap interface and the paper versions of forms (Supplementary Figure S1) – key collaborators (CP, NM, LM) accessed a test environment and provided feedback prior to database finalisation and launch.

4. Script design and testing for migration.

5. Data cleaning of legacy dataset.

6. Training and REDCap accounts management for 63 collaborators.

7. Migration of legacy dataset and quality control of migrated data.

8. Post-migration data checking and feedback on use of the new platform.

9. Summary reports of process, data quality and audit trail of project.

In total, 670 patient records and 7431 clinical forms, with data from 338 data fields, were successfully migrated to the new REDCap database. A median value of 11 clinical forms (IQR: 6-18), and 3,718 data points (IQR: 2,028-6084) were migrated per patient. A summary of all changes is indicated in Suppl Tables S1- S4 and current full data forms in use in the JDCBS new forms are shown in Supplementary Figure S1.

An important change was to align with UK guidance on recording of ethnicity and heritage using the UK NHS Data Model Ethnicity Codes (17 categories) see Supplementary Table S4, implemented in the new database [8]. The original system of 9 categories used in JDCBS is used to report this analysis since that could be implemented for all cases, 2000-2025

**Comparison of ethnicity changes with UK population estimates**

To assess whether changes in ethnicity within JDCBS reflected changes in the wider UK population, population estimates were obtained from the Office for National Statistics (ONS) Annual Population Survey (APS) [9]. As APS data were available from 2004, annual population estimates were averaged across 2004–2011 and 2012–2025 to represent the early and late JDCBS cohorts, respectively.

To enable comparison between JDCBS and APS, ethnicity was grouped into four categories: White, Black, Asian and Other. Within JDCBS, Black African, Black Caribbean and Black Other were combined as Black, while Indian, Pakistani and Bangladeshi were combined as Asian. Remaining ethnicities were grouped as Other.

For each ethnicity, the change in proportion between the early and late periods was calculated for JDCBS and APS. Differences in JDCBS proportions are presented with 95% confidence intervals and compared with the corresponding change estimated from the APS.

**Supplementary references (referred to in Supplementary methods or Tables S1- S4)**
