## Supplementary Figures for "Analysis of UK Juvenile Dermatomyositis Cohort and Biomarker Study over 25-years reveals recent fall in time from symptom onset to diagnosis"

Supplementary Figure S1 - Current UK Juvenile Dermatomyositis Cohort Biomarker Study and Repository (JDCBS) Data collection forms in the following order:

- JDCBS Clinical Form A
- JDCBS Clinical Form B
- JDCBS Clinical Form C
- JDCBS Clinical Flare Form
- JDCBS Discharge Form

All JDCBS data collection forms can be found on the JDCBS website <u>at the following link.</u>

### JDCBS - Form A - Demographic and Diagnostic Information

#### Patient Information

**Date of birth (DD/MM/YYYY)**: ____ /_____ /______

**Biological sex:**

- ☐ Not known (not recorded)
- ☐ Male
- ☐ Female
- ☐ Indeterminate (unable to be classified as either male or female)

**Gender at diagnosis same as biological sex?**

- ☐ Not known (not asked)
- ☐ Yes - the patient's gender identity is the same as their gender assigned at birth
- ☐ No - the patient's gender identity is not the same as their gender assigned at birth
- ☐ Not stated

**Ethnicity:**

- ☐ British
- ☐ Irish
- ☐ Any other White background
- ☐ Mixed White and Black Caribbean
- ☐ Mixed White and Black African
- ☐ Mixed White and Asian
- ☐ Any other mixed background
- ☐ Indian
- ☐ Pakistani
- ☐ Bangladeshi
- ☐ Any other Asian background
- ☐ Caribbean
- ☐ African
- ☐ Any other Black background
- ☐ Chinese
- ☐ Any other ethnic group
- ☐ Not stated

**Post code: _____________**

**Patient status**

- ☐ Initial visit / diagnosis at JDCBS contributing centre (i.e. GOSH, Alder Hey, BCH, etc)
- ☐ Primary JDCBS contributing centre for JDM care after previous diagnosis elsewhere
- ☐ Seen for occasional care / shared care only at the JDCBS contributing centre
- ☐ Other ____________
- ☐ Not recorded

**NHS/CHI Number:** **NHS number: __ __ __ - __ __ __ - __ __ __ __** **CHI number: __ __ __ __ __ __ __ __ __ __**

**Email Collection Form**

| Email collection date | Parent email address: | Alternate email address: |
| --- | --- | --- |

#### 1. Diagnostic factors and published criteria

**Diagnosis**

- ☐ Not Recorded
- ☐ Juvenile dermatomyositis
- ☐ Juvenile polymyositis
- ☐ Immune-mediated necrotizing myopathy (IMNM)
- ☐ Juvenile Myositis Overlap with SSc
- ☐ Juvenile Myositis Overlap with MCTD
- ☐ Juvenile Myositis Overlap with SLE
- ☐ Juvenile Anti-synthetase syndrome
- ☐ Other: __________________________

**Date of first symptom of myositis** ______ / ______

**Date of diagnosis** ______ / ______

| | | | |
| --- | --- | --- | --- |
| Proximal muscle weakness | ☐ No | ☐ Yes | ☐ Unknown |
| Raised muscle enzymes | ☐ No | ☐ Yes | ☐ Unknown |
| Typical skin features of JDM (Gottron's / Heliotrope) | ☐ No | ☐ Yes | ☐ Unknown |
| **Was an MRI scan done at diagnosis?** | ☐ No | ☐ Yes | ☐ Unknown |

**If yes, what was the result?** (MRI scan abnormal - consistent with myositis (STIR images showing muscle oedema).)

- ☐ Normal
- ☐ Abnormal but not consistent with myositis
- ☐ Abnormal consistent with myositis
- ☐ Not available

| | | | |
| --- | --- | --- | --- |
| **Was a muscle biopsy done at diagnosis?** | ☐ No | ☐ Yes | ☐ Unknown |

**If yes, what was the result?** (Muscle biopsy abnormal consistent with myositis - defined by validated muscle biopsy score [total score of 0-27] if possible; For muscle biopsy tool, refer to Varsani H et al, Annals Rheumatic Dis 2015; 74(1):204-10) **[1]**

- ☐ Normal
- ☐ Abnormal but not consistent with myositis
- ☐ Abnormal consistent with myositis
- ☐ Not available

Muscle biopsy tool data if available:

| Inflammatory domain | Muscle fibre domain | Vascular domain | Connective tissue domain | Total score |
| --- | --- | --- | --- | --- |
| _______________/12 | _______________/10 | _______________/3 | ________________/2 | _____________/**27** |

**Overall impression of abnormality VAS (in cm, from 0.0 - 10.0)** __ __ . __ **/10.0**

**Was electron microscopy done on muscle biopsy?** ☐ No ☐ Yes ☐ Unknown

- **If yes, were tubuloreticular inclusions present?** ☐ Absent ☐ Infrequent ☐ Frequent

**Was an EMG done at diagnosis?** ☐ No ☐ Yes ☐ Unknown

If yes, what was the result: ☐ Normal ☐ Abnormal consistent with myositis ☐ Abnormal but not consistent with myositis ☐ Not available

**Were Myositis Autoantibodies tested at diagnosis?** ☐ No ☐ Yes ☐ Unknown

**Date sample collected for Myositis Autoantibodies test (DD/MM/YYYY)** : ____ / ____ / _______

**Positive Myositis Specific Autoantibodies?**

- ☐ Nil - Negative
- ☐ Anti-TIF1g
- ☐ Anti-NXP2
- ☐ Anti-MDA5
- ☐ Anti-Mi2
- ☐ Anti-SRP
- ☐ Anti-HMGCR
- ☐ Anti-SAE
- ☐ Anti-Jo1
- ☐ Anti-PL7
- ☐ Anti-PL12
- ☐ Anti-OJ
- ☐ Anti-EJ
- ☐ Anti-Zo
- ☐ Anti-KS
- ☐ Anti-Ha
- ☐ Unknown band(s)

**Positive Myositis Associated Autoantibodies?**

- ☐ Nil - Negative
- ☐ Anti-PmScl
- ☐ Anti-U1RNP
- ☐ Anti-Ro52
- ☐ Anti-Ro60
- ☐ Anti-Ku
- ☐ Anti-Scl70
- ☐ Anti-mitochondrial antibody M2
- ☐ Anti-U3RNP
- ☐ Anti-CN1a

**Testing method for MSAs/MAAs:**

☐ Immuno-precipitation ☐ ELISA ☐ Line blot ☐ Other __________ ☐ Unknown

**Local or send away test?**

☐ Local ☐ University of Bath Serology Service ☐ Immunology Lab at Royal United Hospitals Bath

☐ Send away: location __________________________ ☐ Unknown

**Bohan and Peter criteria [2]:** will be automatically calculated on the database once the above section data has been entered.

#### EULAR/ACR classification criteria [3]

*Muscle weakness*

| | | | |
| --- | --- | --- | --- |
| Objective symmetric weakness, usually progressive, of the proximal upper extremities | ☐ No | ☐ Yes | ☐ Unknown |
| Objective symmetric weakness, usually progressive, of the proximal lower extremities | ☐ No | ☐ Yes | ☐ Unknown |
| Neck flexors are relatively weaker than neck extensors | ☐ No | ☐ Yes | ☐ Unknown |
| In the legs proximal muscles are relatively weaker than distal muscles | ☐ No | ☐ Yes | ☐ Unknown |

Skin manifestations

| | | | |
| --- | --- | --- | --- |
| Heliotrope rash | ☐ No | ☐ Yes | ☐ Unknown |
| Gottron's papules | ☐ No | ☐ Yes | ☐ Unknown |
| Gottron's sign | ☐ No | ☐ Yes | ☐ Unknown |

*Other clinical manifestations*

| | | | |
| --- | --- | --- | --- |
| Dysphagia or esophageal dysmotility | ☐ No | ☐ Yes | ☐ Unknown |

*Laboratory measurements*

| | | | |
| --- | --- | --- | --- |
| Anti-Jo-1 (anti-histidyl-tRNA synthetase) autoantibody present | ☐ No | ☐ Yes | ☐ Unknown |
| Elevated serum levels of creatine kinase (CK) or lactate dehydrogenase (LDH) or aspartate aminotransferase (ASAT/AST/SGOT) or alanine aminotransferase (ALAT/ALT/SGPT) | ☐ No | ☐ Yes | ☐ Unknown |

*Muscle biopsy features - presence of:*

| | | | |
| --- | --- | --- | --- |
| Endomysial infiltration of mononuclear cells surrounding, but not invading, myofibres | ☐ No | ☐ Yes | ☐ Unknown |
| Perimysial and/or perivascular infiltration of mononuclear cells | ☐ No | ☐ Yes | ☐ Unknown |
| Perifascicular atrophy | ☐ No | ☐ Yes | ☐ Unknown |
| Rimmed vacuoles | ☐ No | ☐ Yes | ☐ Unknown |

**EULAR/ACR classification**: will be automatically calculated on the database once the above section data has been entered.

#### 2. Other baseline immunology at time of diagnosis

| Result | | Sample Date | Value/Titre *(please specify unit of value)* |
|---|---|---|---|
| **RF** | ☐ Negative ☐ Positive ☐ Not done | | Value: ________________ ☐ IU/mL ☐ Other _____ |
| **ANA** | ☐ Negative ☐ Positive ☐ Not done | | Titre: ________________<br>☐ Nuclear homogenous ☐ Nuclear other ______<br>☐ Nuclear speckled ☐ Cytoplasmic<br>☐ Nuclear nucleolar ☐ Unknown |
| **dsDNA** | ☐ Negative ☐ Positive ☐ Not done | | Titre: _______________ |
| **C3** | ☐ Normal ☐ Abnormal ☐ Not done | | ______________ ☐ g/L ☐ mg/dL ☐ Other _____ |
| **C4** | ☐ Normal ☐ Abnormal ☐ Not done | | ______________ ☐ g/L ☐ mg/dL ☐ Other _____ |
| **IgG** | ☐ Normal ☐ Abnormal ☐ Not done | | ______________ ☐ g/L ☐ Other _____ |
| **IgA** | ☐ Normal ☐ Abnormal ☐ Not done | | ______________ ☐ g/L ☐ Other _____ |
| **IgM** | ☐ Normal ☐ Abnormal ☐ Not done | | ______________ ☐ g/L ☐ Other _____ |

#### 3. Past medical history

**Does this patient have history of any other autoimmune disease?** ☐ No ☐ Yes, tick below all that applies ☐ Unknown

- ☐ Autoimmune thyroid disease
- ☐ Insulin dependent diabetes
- ☐ Coeliac disease
- ☐ Psoriasis
- ☐ Inflammatory bowel disease
- ☐ Vitiligo
- ☐ Addison's disease
- ☐ Autoimmune uveitis
- ☐ Myasthenia Gravis
- ☐ Pernicious anaemia
- ☐ Multiple sclerosis
- ☐ Sjogren's
- ☐ Juvenile idiopathic arthritis
- ☐ Systemic lupus erythematosus
- ☐ Scleroderma
- ☐ Other autoimmune disease, specify__________________

#### 4. Treatments received prior to diagnosis of JDM

**Did this patient receive systemic glucocorticoid prior to diagnosis of JDM?** ☐ No ☐ Yes, tick all that apply ☐ Unknown

- ☐ Oral corticosteroids
- ☐ Intravenous corticosteroids
- ☐ Intramuscular corticosteroids

**Patient received any synthetic or biologic DMARD prior to diagnosis?** ☐ No ☐ Yes, see below ☐ Unknown

- ☐ Methotrexate
- ☐ Ciclosporin A
- ☐ Azathioprine
- ☐ Hydroxychloroquine
- ☐ IV Immunoglobulin
- ☐ Mycophenolate mofetil
- ☐ Cyclophosphamide
- ☐ Rituximab
- ☐ Infliximab
- ☐ Adalimumab
- ☐ Etanercept
- ☐ Plasmapheresis
- ☐ Other ______

#### 5. Family history

**Does this patient have family history of any autoimmune disease (first degree relative only)?**

☐ No ☐ Yes, tick below all that apply ☐ Unknown

- ☐ Rheumatoid arthritis
- ☐ Autoimmune thyroid disease
- ☐ Insulin dependent diabetes
- ☐ Coeliac disease
- ☐ Psoriasis
- ☐ Inflammatory bowel disease
- ☐ Primary biliary cirrhosis
- ☐ Vitiligo
- ☐ Addison's disease
- ☐ Autoimmune uveitis
- ☐ Myasthenia Gravis
- ☐ Pernicious anaemia
- ☐ Multiple sclerosis
- ☐ Sjogren's
- ☐ Juvenile idiopathic arthritis
- ☐ Systemic lupus erythematosus
- ☐ Scleroderma
- ☐ Other autoimmune disease

**PLEASE COMPLETE FORM B and FORM C**

### JDCBS - Form B - Disease Activity and Medications

#### 1. Patient reported symptoms (history) relating to myositis

| | | | | | | | |
|---|---|---|---|---|---|---|---|
| **Rash** | ☐ No | ☐ Yes | ☐ Unknown | **Joint pain** | ☐ No | ☐ Yes | ☐ Unknown |
| **Weakness** | ☐ No | ☐ Yes | ☐ Unknown | **Joint stiffness** | ☐ No | ☐ Yes | ☐ Unknown |
| **Fever** | ☐ No | ☐ Yes | ☐ Unknown | **Joint swelling** | ☐ No | ☐ Yes | ☐ Unknown |
| **Alopecia** | ☐ No | ☐ Yes | ☐ Unknown | **Dyspnoea** | ☐ No | ☐ Yes | ☐ Unknown |
| **Weight loss** | ☐ No | ☐ Yes | ☐ Unknown | **Dysphonia** | ☐ No | ☐ Yes | ☐ Unknown |
| **Fatigue** | ☐ No | ☐ Yes | ☐ Unknown | **Dysphagia** | ☐ No | ☐ Yes | ☐ Unknown |
| **Mouth ulcers** | ☐ No | ☐ Yes | ☐ Unknown | **Chest pain** | ☐ No | ☐ Yes | ☐ Unknown |
| **Headache** | ☐ No | ☐ Yes | ☐ Unknown | **Abdominal pain** | ☐ No | ☐ Yes | ☐ Unknown |
| **Irritability** | ☐ No | ☐ Yes | ☐ Unknown | **Melaena** | ☐ No | ☐ Yes | ☐ Unknown |
| **Raynaud's** | ☐ No | ☐ Yes | ☐ Unknown | **Facial / body swelling** | ☐ No | ☐ Yes | ☐ Unknown |
| **Myalgia** | ☐ No | ☐ Yes | ☐ Unknown | | | | |

#### 2. Growth *(Measured at date of visit or most recent visit)*

Height measured? ☐ No ☐ Yes: __ __ __ cm ☐ Unknown

Weight measured? ☐ No ☐ Yes: __ __ __ . __ kg ☐ Unknown

#### 3. Muscular involvement due to myositis

☐ No muscular involvement due to myositis

Presence of symmetric proximal muscle weakness ☐ No ☐ Yes ☐ Unknown

Childhood myositis associated scale (CMAS) score completed? ☐ No ☐ Yes: **____/52** ☐ Unknown

| | | | | | | |
|---|---|---|---|---|---|---|
| **Head elevation (neck flexion)** | ☐ Unable | ☐ 1-9 seconds | ☐ 10-29 seconds | ☐ 30-59 seconds | ☐ 60-119 seconds | ☐ ≥ 2 minutes |
| **Leg raise / touch object** | ☐ Unable to lift leg of the table | ☐ Able to clear table, but cannot touch object (examiner's hand) | ☐ Able to lift leg high enough to touch object (examiner's hand) | | | |
| **Straight leg lift / duration** | ☐ Unable | ☐ 1-9 seconds | ☐ 10-29 seconds | ☐ 30-59 seconds | ☐ 60-119 seconds | ☐ ≥ 2 minutes |
| **Supine to prone** | ☐ Unable. Has difficulty even turning onto side; able to pull right arm under torso only slightly or not at all. | ☐ Turns onto side fairly easily but cannot fully free right arm and is unable to fully assume a prone position. | ☐ Easily turns onto side, has some difficulty freeing arm, but fully frees arm and assumes a prone position. | ☐ Easily turns over, fully frees right arm with no difficulty. | | |
| **Sit ups** | ☐ Hands on thighs with counterbalance | ☐ Hands across chest with counterbalance | ☐ Hands behind head with counterbalance | ☐ Hands on thighs without counterbalance | ☐ Hands across chest without counterbalance | ☐ Hands behind head without counterbalance |
| **Supine to sit** | ☐ Unable by self | ☐ Much difficulty. Very slow, struggles greatly, barely makes it, almost unable. | ☐ Some difficulty. Able but is somewhat slow, struggles some. | ☐ No difficulty. | | |
| **Arm raise / straighten** | ☐ Cannot raise wrists up to level of the acromioclavicular joint. | ☐ Can raise wrists at least up to the level of the acromioclavicular joint but not above top of head. | ☐ Can raise wrists above top of head but cannot raise arms straight above head so that elbows are in fully extension. | ☐ Can raise arms straight above head so that elbows are in fully extension. | | |
| **Arm raise duration** | ☐ Unable | ☐ 1-9 seconds | ☐ 10-29 seconds | ☐ 30-59 seconds | ☐ ≥ 60 seconds | |
| **Floor sit: Going from a standing position to a sitting position on the floor** | ☐ Unable. Afraid to even try, even if allowed to use | ☐ Much difficulty. Able, but needs to hold onto a chair for support during decent. Unable or unwilling to try if not allowed to use a chair for support. | ☐ Some difficulty. Can go from stand to sit without using a chair for support but has at least some difficulty during decent. May need Gower's. Descends somewhat slowly and / or apprehensively; may not have full control of balance as manoeuvres into sit. | ☐ No difficulty. Requires no compensatory manoeuvring. | | |
| **Floor rise: going from a kneeling position to a standing position** | ☐ Unable, even if allowed to place hands on side of chair | ☐ Much difficulty. Able, but needs to place hands on side of seat. Unable if not allowed to place hands on sides of seat. | ☐ Moderate difficulty. Able, but needs to place hands on knees/thighs. Does not need to place hands on side of seat. | ☐ Mild difficulty. Does not need to place hands on seat, knees, or thigh, but at least some difficulty during ascent. | ☐ No difficulty. | |
| **All fours manoeuvre** | ☐ Unable to go from prone to an all-fours position. | ☐ Barely able to assume and maintain all fours position. Unable to raise head to look straight ahead. | ☐ Can maintain all fours position with back straight and head raised (so as to look straight ahead) but cannot creep (crawl) forward. | ☐ Can maintain all fours, look straight ahead and creep (crawl) forward. | ☐ Maintains balance while lifting and extending one leg. | |
| **Chair rise** | ☐ Unable to rise up from chair, even if allowed to place hands on sides of chair seat. | ☐ Much difficulty. Able, but needs to place hands on side of seat. Unable if not allowed to place hands on sides of seat. | ☐ Moderate difficulty. Able, but needs to place hands on knees /thighs. Does not need to place hands on side of seat. | ☐ Mild difficulty. Does not need to place hands on seat, knees, or thigh, but at least some difficulty during ascent. | ☐ No difficulty. | |
| **Stool step** | ☐ Unable. | ☐ Much difficulty. Able but needs to place one hand on exam table (or examiner's hand). | ☐ Some difficulty. Able, does not need to use exam table for support but does need to use hand on knee/thigh. | ☐ Able. Does not need to use exam table or hand on knee/thigh. | | |
| **Pick-up** | ☐ Unable to bend over and pick up a pencil from the floor. | ☐ Much difficulty. Able, but relies heavily on support gained by placing hands on knees / thighs. | ☐ Some difficulty. Has some difficulty (but not 'much difficulty'). Needs at least minimally and briefly place hand(s) on knees / thighs for support. Is somewhat slow. | ☐ No difficulty. No compensatory manoeuvre necessary. | | |

Manual Muscle Testing (MMT8) score completed? ☐ No ☐ Yes, see below ☐ Unknown

| | | | | | | | | | | | |
|---|---|---|---|---|---|---|---|---|---|---|---|
| **Shoulder abduction** | 0 | 1 | 2 | 3 | 4 | 5 | 6 | 7 | 8 | 9 | 10 |
| **Elbow flexion** | 0 | 1 | 2 | 3 | 4 | 5 | 6 | 7 | 8 | 9 | 10 |
| **Wrist extension** | 0 | 1 | 2 | 3 | 4 | 5 | 6 | 7 | 8 | 9 | 10 |
| **Knee extension** | 0 | 1 | 2 | 3 | 4 | 5 | 6 | 7 | 8 | 9 | 10 |
| **Ankle dorsiflexion** | 0 | 1 | 2 | 3 | 4 | 5 | 6 | 7 | 8 | 9 | 10 |
| **Neck flexion** | 0 | 1 | 2 | 3 | 4 | 5 | 6 | 7 | 8 | 9 | 10 |
| **Hip abduction** | 0 | 1 | 2 | 3 | 4 | 5 | 6 | 7 | 8 | 9 | 10 |
| **Hip extension** | 0 | 1 | 2 | 3 | 4 | 5 | 6 | 7 | 8 | 9 | 10 |
| **MMT8 SCORE** | | | | | | | | | | | **____/80** |

**VAS score for global muscle disease activity measured? (in cm, from 0.0 – 10.0)** ☐ No ☐ Yes: __ __ . __ /10.0 cm ☐ Unknown

#### 4. Skeletal involvement due to myositis

| | | | |
|---|---|---|---|
| **Arthritis** | ☐ No | ☐ Yes | ☐ Unknown |
| **Joint contractures** | ☐ No | ☐ Yes | ☐ Unknown |
| **Joints with limited ROM** | ☐ No | ☐ Yes | ☐ Unknown |

**VAS score for global skeletal disease activity measured? (in cm, from 0.0 – 10.0)** ☐ No ☐ Yes: __ __ . __ / 10.0 cm ☐ Unknown

#### 5. Cutaneous involvement due to myositis

| | | | |
|---|---|---|---|
| **Gottron's papules** | ☐ No | ☐ Yes | ☐ Unknown |
| **Heliotrope rash** | ☐ No | ☐ Yes | ☐ Unknown |
| **Periungual erythema** | ☐ No | ☐ Yes | ☐ Unknown |
| **Periungual capillary loop changes** | ☐ No | ☐ Yes | ☐ Unknown |
| **Measure of capillary density (if available): _______** | | | |
| **Malar or facial erythema** | ☐ No | ☐ Yes | ☐ Unknown |
| **Linear extensor erythema** | ☐ No | ☐ Yes | ☐ Unknown |
| **'V' sign** | ☐ No | ☐ Yes | ☐ Unknown |
| **Shawl sign** | ☐ No | ☐ Yes | ☐ Unknown |
| **Non-sun exposed erythema** | ☐ No | ☐ Yes | ☐ Unknown |
| **Extensive cutaneous erythema which may include erythroderma** | ☐ No | ☐ Yes | ☐ Unknown |
| **Livedo reticularis** | ☐ No | ☐ Yes | ☐ Unknown |

**Abbreviated Cutaneous Assessment Tool Activity Score (CAT)** [1] will be automatically calculated on the database once the above section is completed.

| | | | |
|---|---|---|---|
| **Cutaneous ulceration** | ☐ No | ☐ Yes | ☐ Unknown |
| **Mucous membrane lesions** | ☐ No | ☐ Yes | ☐ Unknown |
| **Mechanic's hands** | ☐ No | ☐ Yes | ☐ Unknown |
| **Cuticular overgrowth** | ☐ No | ☐ Yes | ☐ Unknown |
| **Subcutaneous oedema** | ☐ No | ☐ Yes | ☐ Unknown |
| **Panniculitis** | ☐ No | ☐ Yes | ☐ Unknown |
| **Alopecia (non-scarring)** | ☐ No | ☐ Yes | ☐ Unknown |
| **Abdominal pain** | ☐ No | ☐ Yes | ☐ Unknown |
| **Calcinosis (associated with active disease)** | ☐ No | ☐ Yes | ☐ Unknown |

**Is the calcinosis new, improving, the same or worsening?**

☐ New ☐ Improving ☐ The same ☐ Worsening

**Modified DAS** [2] will be automatically calculated on the database once the above section is completed.

**VAS score for global cutaneous disease activity measured?** (in cm, from 0.0 – 10.0) ☐ No ☐ Yes:__ __ . __ / 10.0 cm ☐ Unknown

#### 6. Features suggestive of myositis overlap

**In the clinician's opinion, does this patient have a myositis overlap condition?** ☐ No ☐ Yes, see below ☐ Unknown

☐ Scleroderma ☐ Lupus ☐ Mixed Connective Tissue Disease (RNP +ve) ☐ Other ________________

| | | | |
|---|---|---|---|
| **Raynaud's phenomenon:** | ☐ No | ☐ Yes | ☐ Unknown |
| **Sclerodactyly:** | ☐ No | ☐ Yes | ☐ Unknown |

#### 7. Gastro-intestinal involvement due to myositis

| | | | |
|---|---|---|---|
| **Dysphagia** | ☐ No | ☐ Yes | ☐ Unknown |
| **Abdominal pain** | ☐ No | ☐ Yes | ☐ Unknown |
| **Gastro-intestinal ulceration** | ☐ No | ☐ Yes | ☐ Unknown |

Were the following tests performed since last form completion?

| | | | |
|---|---|---|---|
| **Radiology** | ☐ Normal | ☐ Abnormal | ☐ Not done |
| **Endoscopy** | ☐ Normal | ☐ Abnormal | ☐ Not done |
| **Biopsy** | ☐ Normal | ☐ Abnormal | ☐ Not done |

**VAS score for global gastro-intestinal disease activity measured?** (in cm, from 0.0 – 10.0)
☐ No ☐ Yes: __ __ . __ / 10.0 cm ☐ Unknown

#### 8. Pulmonary involvement due to myositis

| | | | |
|---|---|---|---|
| **Pulmonary involvement/ respiratory muscle weakness** | ☐ No | ☐ Yes | ☐ Unknown |
| **Dysphonia** | ☐ No | ☐ Yes | ☐ Unknown |
| **Interstitial lung disease** | ☐ No | ☐ Yes | ☐ Unknown |

**Tests performed since last form completion?**

| | | | |
|---|---|---|---|
| **PFT** | ☐ Normal | ☐ Abnormal | ☐ Not done |
| **CXR** | ☐ Normal | ☐ Abnormal | ☐ Not done |
| **CT** | ☐ Normal | ☐ Abnormal | ☐ Not done |

**VAS score for global pulmonary disease activity measured?** (in cm, from 0.0 – 10.0) ☐ No ☐ Yes: __ __ . __ / 10.0 cm ☐ Unknown

#### 9. Cardiovascular involvement due to myositis

**Cardiovascular involvement** ☐ No ☐ Yes ☐ Unknown
*(Cardiac dysfunction including pericarditis, myocarditis or cardiomyopathy)*

Blood pressure measured: ☐ No ☐ Yes:____/____ mmHg ☐ Unknown

Were the following tests performed since last form completion?

| | | | |
|---|---|---|---|
| **ECG** | ☐ Normal | ☐ Abnormal | ☐ Not done |
| **Echo** | ☐ Normal | ☐ Abnormal | ☐ Not done |
| **MRI/PET** | ☐ Normal | ☐ Abnormal | ☐ Not done |
| **Stress test** | ☐ Normal | ☐ Abnormal | ☐ Not done |

**VAS score for global cardiovascular disease activity measured?** (in cm, from 0.0 – 10.0) ☐ No ☐ Yes:__ __.__/10.0 cm ☐ Unknown

#### 10. Constitutional features due to myositis

| | | | |
|---|---|---|---|
| **Fever (>38 degrees C)** | ☐ No | ☐ Yes | ☐ Unknown |
| **Weight loss (>5%)** | ☐ No | ☐ Yes | ☐ Unknown |
| **Fatigue** | ☐ No | ☐ Yes | ☐ Unknown |
| **School absence** | ☐ No | ☐ Yes | ☐ Unknown |
| **Work absence** | ☐ No | ☐ Yes | ☐ Unknown |
| **Stopped PE / sport** | ☐ No | ☐ Yes | ☐ Unknown |

**VAS score for global constitutional disease activity measured**? (in cm, from 0.0 – 10.0) ☐ No ☐ Yes:__ __.__/10.0 cm ☐ Unknown

#### 11. Global disease assessment by clinician

Physician Visual Analogue Scale (VAS) score for global disease activity measured? (in cm, from 0.0 – 10.0)
☐ No ☐ Yes: __ __ . __ /10.0 cm ☐ Unknown

Physician Visual Analogue Scale (VAS) score for global extra-muscular disease activity measured? (in cm, from 0.0 – 10.0)
☐ No ☐ Yes: __ __ . __ /10.0 cm ☐ Unknown

In the clinician's opinion, has the disease improved/the same/worsening since the last review?
☐ Improving ☐ Same ☐ Worsening

#### 12. Global disease assessment by patient / parent

Patient / parent Visual Analogue Scale (VAS) score for global disease activity measured? (in cm, from 0.0 – 10.0)
☐ No ☐ Yes: __ __ . __ /10.0 cm ☐ Unknown

- Who completed the form? ☐ Mother ☐ Father ☐ Other carer ☐ Patient ☐ Unknown

Patient / parent Visual Analogue Scale (VAS) score for pain measured? (in cm, from 0.0 – 10.0)
☐ No ☐ Yes: __ __ . __ /10.0 cm ☐ Unknown

#### 13. Patient / parent reported outcome measure (PROM)

**PROM of function**
☐ CHAQ. Score (0-3): __ . __ __ __
☐ Other ________ . Score: _________

**PROM of quality of life**
CHQ. Score: _____________
☐ Other ________ . Score: _________

#### 14. Investigations done: ☐ No ☐ Yes ☐ Pending

| **Results** | | | | **Value** *(please specify unit if different from below)* | **Sample Date** |
|---|---|---|---|---|---|
| **Hb** | ☐ Normal | ☐ Abnormal | ☐ Not done | g/L | |
| **WBC** | ☐ Normal | ☐ Abnormal | ☐ Not done | $10^9$/L | |
| **WBC Diff: Neut** | ☐ Normal | ☐ Abnormal | ☐ Not done | $10^9$/L | |
| **WBC Diff: Lymph** | ☐ Normal | ☐ Abnormal | ☐ Not done | $10^9$/L | |
| **Platelets** | ☐ Normal | ☐ Abnormal | ☐ Not done | $10^9$/L | |
| **ESR** | ☐ Normal | ☐ Abnormal | ☐ Not done | mm/hr | |
| **Ferritin** | ☐ Normal | ☐ Abnormal | ☐ Not done | mcg/L | |
| **CRP** | ☐ Normal | ☐ Abnormal | ☐ Not done | mg/L | |

Elevation of any muscle enzymes above normal range? ☐ Yes ☐ No ☐ Unknown

| If yes, please complete the below:<br>(*Please mark Elevated/Low according to your Trust indications*) | | | | | **Value** | **Units** (please specify if other) | |
|---|---|---|---|---|---|---|---|
| **CK** | ☐ Normal | ☐ Elevated | ☐ Low | ☐ Not done | | ☐ U/L | ☐ Other |
| **LDH** | ☐ Normal | ☐ Elevated | ☐ Low | ☐ Not done | | ☐ U/L | ☐ Other |
| **ALT** | ☐ Normal | ☐ Elevated | ☐ Low | ☐ Not done | | ☐ U/L | ☐ Other |
| **AST** | ☐ Normal | ☐ Elevated | ☐ Low | ☐ Not done | | ☐ U/L | ☐ Other |
| **Aldolase** | ☐ Normal | ☐ Elevated | ☐ Low | ☐ Not done | | ☐ U/L | ☐ Other |

#### 15. Specimens collected from this visit

☐ Preservative-free heparin tube - green cap (for PBMC)
☐ EDTA tube - red cap (for DNA and plasma)
☐ Plain tube - white cap (for serum)
☐ Biopsy

#### 16. Treatment

**Is the patient on treatment (now or since last visit)?** ☐ No ☐ Yes ☐ Unknown

***Dose Unit*** *includes: (1) mg, (2) g, (3) mcg, (4) Other (please specify).*
***Frequency*** *includes: (1) Daily, (2) __x/day, (3) Every other day, (4) 2x/week, weekly, (5) Every other week, (6) Every month, (7) As needed, (8) One time, (9) 3 consecutive daily doses/month, (10) Other (please specify).*
***Route*** *includes: (1) Oral, (2) Intravenous, (3) Intramuscular, (4) Topical, (5) Intradermal, (6) Subcutaneous, (7) Intra-articular, (8) Intraocular, (9) Other (please specify).*
***Discontinuation reason*** *includes: (1) Primary failure (never worked), (2) Secondary failure (worked initially but less good over time), (3) Disease improvement/remission, (4) Adverse event, (5) Intolerance, (6) Chronic non-adherence, (7) Patient choice, (8) Completed course.*

| Medication | Dose (unit) | Frequency | Route | Start date | On-going? | Stop date | Discontinuation reason |
| --- | --- | --- | --- | --- | --- | --- | --- |
| **Adalimumab** | | | | | Yes \| No | | |
| **Azathioprine** | | | | | Yes \| No | | |
| **Baricitinib** | | | | | Yes \| No | | |
| **Ciclosporin** | | | | | Yes \| No | | |
| **Methylprednisolone acetate \| Depomedrone** | | | | | Yes \| No | | |
| **Methylprednisolone** | | | | | Yes \| No | | |
| **Prednisolone** | | | | | Yes \| No | | |
| **Hydrocortisone** | | | | | Yes \| No | | |
| **Tacrolimus** | | | | | Yes \| No | | |
| **Cyclophosphamide** | | | | | Yes \| No | | |
| **Etanercept** | | | | | Yes \| No | | |
| **Hydroxychloroquine** | | | | | Yes \| No | | |
| **Immunoglobulin** | | | | | Yes \| No | | |
| **Infliximab** | | | | | Yes \| No | | |
| **Methotrexate** | | | | | Yes \| No | | |
| **Mycophenolate mofetil** | | | | | Yes \| No | | |
| **Plasmapheresis** | | | | | Yes \| No | | |
| **Rituximab** | | | | | Yes \| No | | |
| **Ruxolitinib** | | | | | Yes \| No | | |
| **Tofacitinib** | | | | | Yes \| No | | |
| **Other** | | | | | Yes \| No | | |

**Maximum dose of corticosteroids** received between this visit and the previous visit (mg/day): _______________

**Number of days / pulses received** between this visit and the previous visit: _______________

There is clinician's concern regarding **chronic non-adherence** to:

☐ medication
☐ physiotherapy / occupational therapy exercises
☐ none

The patient is doing a **regular exercise routine** prescribed by a healthcare professional aimed at improving / maintaining:

☐ range of movement
☐ muscle strength
☐ none

#### 17. Flares

Has the patient flared since last visit? ☐ No ☐ Yes ☐ Unknown

IF YES, PLEASE COMPLETE A NEW **FLARE FORM**.
IF THIS IS THE BASELINE OR AN ANNUAL VISIT, PLEASE ALSO COMPLETE **FORM C**

**References:** 1. Huber et al, 2007, PMID: 17890275 2. Lam et al, 2011, PMID: 21978999

### JDCBS - Form C: Damage Items

#### 1. Muscular - damage items (present for >6 months)

☐ No muscular damage

| | | | |
|---|---|---|---|
| Muscle atrophy (clinical) | ☐ No | ☐ Yes | ☐ Unknown |
| Muscle weakness not attributable to active muscle disease | ☐ No | ☐ Yes | ☐ Unknown |
| Muscle dysfunction: disease in aerobic exercise capacity | ☐ No | ☐ Yes | ☐ Unknown |
| **VAS score for muscle disease damage measured? (in cm, from 0.0 – 10.0)** | ☐ No | ☐ Yes: __ __ . __ /10.0cm | ☐ Unknown |

#### 2. Skeletal - damage items (present for >6 months)

☐ No skeletal damage

| | | | |
|---|---|---|---|
| Joint contractures (due to myositis) | ☐ No | ☐ Yes | ☐ Unknown |
| Osteoporosis with fracture or vertebral collapse *(excluding avascular necrosis)* | ☐ No | ☐ Yes | ☐ Unknown |
| Avascular necrosis | ☐ No | ☐ Yes | ☐ Unknown |
| Deforming arthropathy | ☐ No | ☐ Yes | ☐ Unknown |
| **VAS score for skeletal disease damage measured? (in cm, from 0.0 – 10.0)** | ☐ No | ☐ Yes: __ __ . __ /10.0cm | ☐ Unknown |

#### 3. Cutaneous - damage items (present for >6 months)

☐ No cutaneous damage

| | | | |
|---|---|---|---|
| Calcinosis (persistent) | ☐ No | ☐ Yes | ☐ Unknown |
| Alopecia (scarring) | ☐ No | ☐ Yes | ☐ Unknown |
| Cutaneous scarring or atrophy (depressed scar or cutaneous atrophy) | ☐ No | ☐ Yes | ☐ Unknown |
| Poikiloderma | ☐ No | ☐ Yes | ☐ Unknown |
| Lipoatrophy / lipodystrophy | ☐ No | ☐ Yes | ☐ Unknown |
| Lesions below include atrophy or dyspigmentation without erythema | ☐ No | ☐ Yes | ☐ Unknown |
| Gottron's papules/sign | ☐ No | ☐ Yes | ☐ Unknown |
| Heliotrope rash | ☐ No | ☐ Yes | ☐ Unknown |
| Malar or facial erythema | ☐ No | ☐ Yes | ☐ Unknown |
| Linear extensor erythema | ☐ No | ☐ Yes | ☐ Unknown |
| 'V' sign | ☐ No | ☐ Yes | ☐ Unknown |
| Shawl sign | ☐ No | ☐ Yes | ☐ Unknown |
| Non-sun exposed erythema | ☐ No | ☐ Yes | ☐ Unknown |

**Cutaneous Assessment Tool Damage Score**[1]: will be automatically calculated on the database once the above is completed.

| | | | |
|---|---|---|---|
| **VAS score for cutaneous disease damage measured? (in cm, from 0.0 – 10.0)** | ☐ No | ☐ Yes: __ __ . __ /10.0cm | ☐ Unknown |

#### 4. Gastrointestinal - damage items (present for >6 months)

☐ No gastrointestinal damage

| | | | |
|---|---|---|---|
| Dysphagia (persistent) | ☐ No | ☐ Yes | ☐ Unknown |
| GI dysmotility, constipation, diarrhoea or persistent abdominal pain | ☐ No | ☐ Yes | ☐ Unknown |
| Infarction or resection of bowel or other gastrointestinal organs | ☐ No | ☐ Yes | ☐ Unknown |
| **VAS score for gastrointestinal disease damage measured?(in cm, from 0.0 – 10.0)** | ☐ No | ☐ Yes: __ __ . __ /10.0cm | ☐ Unknown |

#### 5. Pulmonary - damage items (present for >6 months)

☐ No pulmonary damage

| | | | |
|---|---|---|---|
| Dysphonia (persistent) | ☐ No | ☐ Yes | ☐ Unknown |
| Impaired lung function due to respiratory muscle damage | ☐ No | ☐ Yes | ☐ Unknown |
| Pulmonary fibrosis | ☐ No | ☐ Yes | ☐ Unknown |
| Pulmonary hypertension | ☐ No | ☐ Yes | ☐ Unknown |
| **VAS score for pulmonary disease damage measured? (in cm, from 0.0 – 10.0)** | ☐ No | ☐ Yes: __ __ . __ /10.0cm | ☐ Unknown |

#### 6. Cardiovascular - damage items (present for >6 months)

☐ No cardiovascular damage

| | | | |
|---|---|---|---|
| Hypertension requiring treatment for >6 months | ☐ No | ☐ Yes | ☐ Unknown |
| Ventricular dysfunction or cardiomyopathy | ☐ No | ☐ Yes | ☐ Unknown |
| Assessed in adults (>18 years of age): angina or coronary artery bypass<br>[can be documented in children < 18 years of age if applicable] | ☐ No | ☐ Yes | ☐ Unknown |
| Assessed in adults (>18 years of age): myocardial infarction<br>[can be documented in children < 18 years of age if applicable] | ☐ No | ☐ Yes | ☐ Unknown |
| **VAS score for cardiovascular disease damage measured? (in cm, from 0.0 – 10.0)** | ☐ No | ☐ Yes: __ __ . __ /10.0cm | ☐ Unknown |

#### 7. Peripheral vascular damage (present for >6 months)

☐ No peripheral vascular damage

| | | | |
| --- | --- | --- | --- |
| Tissue or pulp loss | ☐ No | ☐ Yes | ☐ Unknown |
| Digit loss or limb loss or resection | ☐ No | ☐ Yes | ☐ Unknown |
| Venous or arterial thrombosis with swelling, ulceration or venous stasis | ☐ No | ☐ Yes | ☐ Unknown |
| Assessed in adults (>18 years of age): claudication | ☐ No | ☐ Yes | ☐ Unknown |
| **VAS score for peripheral vascular disease damage measured? (in cm, from 0.0 – 10.0)** | ☐ No | ☐ Yes: __ __ . __ /10.0cm | ☐ Unknown |

#### 8. Pubertal status and pregnancy

| | | | | |
| --- | --- | --- | --- | --- |
| Pubertal status of patient (defined by Tanner score) measured? | | ☐ No | ☐ Yes:___/5 | ☐ Unknown |
| Pregnancy | ☐NA | ☐ No | ☐ Yes | ☐ Unknown |

#### 9. Endocrine damage (present for >6 months)

☐ No endocrine damage

| | | | |
| --- | --- | --- | --- |
| Growth failure | ☐ No | ☐ Yes | ☐ Unknown |
| Delay in development of secondary sexual characteristics<br>[>2 SD beyond mean for age] | | | |
| Hirsutism or hypertrichosis | ☐ No | ☐ Yes | ☐ Unknown |
| Irregular menses | ☐ No | ☐ Yes | ☐ Unknown |
| Primary or secondary amenorrhea | ☐ No | ☐ Yes | ☐ Unknown |
| Diabetes mellitus | ☐ No | ☐ Yes | ☐ Unknown |
| In adults (>18 years of age): Infertility - male or female<br>[can be documented in children < 18 years of age if applicable] | ☐ No | ☐ Yes | ☐ Unknown |
| In adults (>18 years of age): sexual dysfunction<br>[can be documented in children < 18 years of age if applicable] | ☐ No | ☐ Yes | ☐ Unknown |
| **VAS score for endocrine disease damage measured? (in cm, from 0.0 – 10.0)** | ☐ No | ☐ Yes: __ __ . __ /10.0cm | ☐ Unknown |

#### 10. Ocular - damage items (present for >6 months)

☐ No ocular damage

| | | | |
| --- | --- | --- | --- |
| Cataract resulting in visual loss | ☐ No | ☐ Yes | ☐ Unknown |
| Visual loss, other, not secondary to cataract | ☐ No | ☐ Yes | ☐ Unknown |
| **VAS score for ocular disease damage measured? (in cm, from 0.0 – 10.0)** | ☐ No | ☐ Yes: __ __ . __ /10.0cm | ☐ Unknown |

#### 11. Infection (present for >6 months)

☐ No infection damage

| | | | |
| --- | --- | --- | --- |
| Chronic infection | ☐ No | ☐ Yes | ☐ Unknown |
| Multiple infections | ☐ No | ☐ Yes | ☐ Unknown |
| **VAS score for infection damage measured? (in cm, from 0.0 – 10.0)** | ☐ No | ☐ Yes: __ __ . __ /10.0cm | ☐ Unknown |

#### 12. Malignancy

| | | | |
| --- | --- | --- | --- |
| Presence of malignancy | ☐ No | ☐ Yes | ☐ Unknown |
| **VAS score for malignancy measured? (in cm, from 0.0 – 10.0)** | ☐ No | ☐ Yes: __ __ . __ /10.0cm | ☐ Unknown |

#### 13. Any other damage

| | | | |
| --- | --- | --- | --- |
| Death | ☐ No | ☐ Yes | ☐ Unknown |
| If yes, date of death: ________________cause of death: ___________________ | | | |
| **VAS score for any other disease damage measured? (in cm, from 0.0 – 10.0)** | ☐ No | ☐ Yes: __ __ . __ /10.0cm | ☐ Unknown |

Details of other damage: __________________________________

#### 14. Global disease assessment - damage

| | | | |
| --- | --- | --- | --- |
| **VAS score of global disease damage measured? (in cm, from 0.0 – 10.0)** | ☐ No | ☐ Yes: __ __ . __ /10.0cm | ☐ Unknown |

#### 15. Family history since baseline *(first degree relative only)*

| | | | |
| --- | --- | --- | --- |
| Is there any new family history of autoimmune disease since baseline | ☐ No | ☐ Yes *(see below)* | ☐ Unknown |

| | | |
| --- | --- | --- |
| ☐ Rheumatoid arthritis | ☐ Primary biliary cirrhosis | ☐ Multiple sclerosis |
| ☐ Autoimmune thyroid disease | ☐ Vitiligo | ☐ Sjogren's |
| ☐ Insulin dependent diabetes | ☐ Addison's disease | ☐ Juvenile idiopathic arthritis |
| ☐ Coeliac disease | ☐ Autoimmune uveitis | ☐ Systemic lupus erythematosus |
| ☐ Psoriasis | ☐ Myasthenia gravis | ☐ Scleroderma |
| ☐ Inflammatory bowel disease | ☐ Pernicious anaemia | ☐ Other autoimmune disease |

**References:** 1. Huber et al, 2007, PMID: 17890275

### JDCBS Flare Form

**Which system flared?** Date of flare (DD/MM/YYYY): ____________

☐ Myositis ☐ Skin disease ☐ Calcinosis ☐ Lung disease ☐ Arthritis ☐ Constitutional symptoms

**Probable trigger for flare**

**Viral infection** ☐No ☐Yes ☐Unknown

**Streptococcal infection** ☐No ☐Yes ☐Unknown

**Other infection** ☐No ☐Yes ☐Unknown

**UV exposure** ☐No ☐Yes ☐Unknown

**Vaccination** ☐No ☐Yes ☐Unknown

**Change in medication** ☐No ☐Yes ☐Unknown

If **yes**, specify drug change______________________

**Core set measures at time of flare:**

**Physician VAS measured? (in cm, from 0.0 – 10.0)**

☐No ☐Yes__ __ . __ /10.0 cm ☐Unknown

**Patient VAS measured? (in cm, from 0.0 – 10.0)**

☐No ☐ Yes__ __ . __ /10.0 cm ☐Unknown

Childhood myositis associated scale (CMAS) score completed? ☐ No ☐ Yes: **____/52** ☐ Unknown

| | | | | | | |
|---|---|---|---|---|---|---|
| **Head elevation (neck flexion)** | ☐ Unable | ☐ 1-9 seconds | ☐ 10-29 seconds | ☐ 30-59 seconds | ☐ 60-119 seconds | ☐ ≥ 2 minutes |
| **Leg raise / touch object** | ☐ Unable to lift leg of the table | ☐ Able to clear table, but cannot touch object (examiner's hand) | ☐ Able to lift leg high enough to touch object (examiner's hand) | | | |
| **Straight leg lift / duration** | ☐ Unable | ☐ 1-9 seconds | ☐ 10-29 seconds | ☐ 30-59 seconds | ☐ 60-119 seconds | ☐ ≥ 2 minutes |
| **Supine to prone** | ☐ Unable. Has difficulty even turning onto side; able to pull right arm under torso only slightly or not at all. | ☐ Turns onto side fairly easily but cannot fully free right arm and is unable to fully assume a prone position. | ☐ Easily turns onto side, has some difficulty freeing arm, but fully frees arm and assumes a prone position. | ☐ Easily turns over, fully frees right arm with no difficulty. | | |
| **Sit ups** | ☐ Hands on thighs with counterbalance | ☐ Hands across chest with counterbalance | ☐ Hands behind head with counterbalance | ☐ Hands on thighs without counterbalance | ☐ Hands across chest without counterbalance | ☐ Hands behind head without counterbalance |
| **Supine to sit** | ☐ Unable by self | ☐ Much difficulty. Very slow, struggles greatly, barely makes it, almost unable. | ☐ Some difficulty. Able but is somewhat slow, struggles some. | ☐ No difficulty. | | |
| **Arm raise / straighten** | ☐ Cannot raise wrists up to level of the acromioclavicular joint. | ☐ Can raise wrists at least up to the level of the acromioclavicular joint but not above top of head. | ☐ Can raise wrists above top of head but cannot raise arms straight above head so that elbows are in fully extension. | ☐ Can raise arms straight above head so that elbows are in fully extension. | | |
| **Arm raise duration** | ☐ Unable | ☐ 1-9 seconds | ☐ 10-29 seconds | ☐ 30-59 seconds | ☐ ≥ 60 seconds | |
| **Floor sit: Going from a standing position to a sitting position on the floor** | ☐ Unable. Afraid to even try, even if allowed to use | ☐ Much difficulty. Able, but needs to hold onto a chair for support during decent. Unable or unwilling to try if not allowed to use a chair for support. | ☐ Some difficulty. Can go from stand to sit without using a chair for support but has at least some difficulty during decent. May need Gower's. Descends somewhat slowly and / or apprehensively; may not have full control of balance as manoeuvres into sit. | ☐ No difficulty. Requires no compensatory manoeuvring. | | |
| **Floor rise: going from a kneeling position to a standing position** | ☐ Unable, even if allowed to place hands on side of chair | ☐ Much difficulty. Able, but needs to place hands on side of seat. Unable if not allowed to place hands on sides of seat. | ☐ Moderate difficulty. Able, but needs to place hands on knees/thighs. Does not need to place hands on side of seat. | ☐ Mild difficulty. Does not need to place hands on seat, knees, or thigh, but at least some difficulty during ascent. | ☐ No difficulty. | |
| **All fours manoeuvre** | ☐ Unable to go from prone to an all-fours position. | ☐ Barely able to assume and maintain all fours position. Unable to raise head to look straight ahead. | ☐ Can maintain all fours position with back straight and head raised (so as to look straight ahead) but cannot creep (crawl) forward. | ☐ Can maintain all fours, look straight ahead and creep (crawl) forward. | ☐ Maintains balance while lifting and extending one leg. | |
| **Chair rise** | ☐ Unable to rise up from chair, even if allowed to place hands on sides of chair seat. | ☐ Much difficulty. Able, but needs to place hands on side of seat. Unable if not allowed to place hands on sides of seat. | ☐ Moderate difficulty. Able, but needs to place hands on knees /thighs. Does not need to place hands on side of seat. | ☐ Mild difficulty. Does not need to place hands on seat, knees, or thigh, but at least some difficulty during ascent. | ☐ No difficulty. | |
| **Stool step** | ☐ Unable. | ☐ Much difficulty. Able but needs to place one hand on exam table (or examiner's hand). | ☐ Some difficulty. Able, does not need to use exam table for support but does need to use hand on knee/thigh. | ☐ Able. Does not need to use exam table or hand on knee/thigh. | | |
| **Pick-up** | ☐ Unable to bend over and pick up a pencil from the floor. | ☐ Much difficulty. Able, but relies heavily on support gained by placing hands on knees / thighs. | ☐ Some difficulty. Has some difficulty (but not 'much difficulty'). Needs at least minimally and briefly place hand(s) on knees / thighs for support. Is somewhat slow. | ☐ No difficulty. No compensatory manoeuvre necessary. | | |

Manual Muscle Testing (MMT8) score completed? ☐ No ☐ Yes, see below ☐ Unknown

| | | | | | | | | | | |
|---|---|---|---|---|---|---|---|---|---|---|
| **Shoulder abduction** | 1 | 2 | 3 | 4 | 5 | 6 | 7 | 8 | 9 | 10 |
| **Elbow flexion** | 1 | 2 | 3 | 4 | 5 | 6 | 7 | 8 | 9 | 10 |
| **Wrist extension** | 1 | 2 | 3 | 4 | 5 | 6 | 7 | 8 | 9 | 10 |
| **Knee extension** | 1 | 2 | 3 | 4 | 5 | 6 | 7 | 8 | 9 | 10 |
| **Ankle dorsiflexion** | 1 | 2 | 3 | 4 | 5 | 6 | 7 | 8 | 9 | 10 |
| **Neck flexion** | 1 | 2 | 3 | 4 | 5 | 6 | 7 | 8 | 9 | 10 |
| **Hip abduction** | 1 | 2 | 3 | 4 | 5 | 6 | 7 | 8 | 9 | 10 |
| **Hip extension** | 1 | 2 | 3 | 4 | 5 | 6 | 7 | 8 | 9 | 10 |
| **MMT8 SCORE** | | | | | | | | | | **____/80** |

**CHAQ score completed? (0-3)** ☐ No ☐ Yes, Score: __ . __ __ __ ☐ Unknown

#### Blood tests

| **Results** | | | | **Value** *(please specify unit if different from below)* |
|---|---|---|---|---|
| **CK** | ☐ Normal | ☐ Abnormal | ☐ Not done | U/L |
| **LDH** | ☐ Normal | ☐ Abnormal | ☐ Not done | U/L |
| **ALT** | ☐ Normal | ☐ Abnormal | ☐ Not done | U/L |
| **AST** | ☐ Normal | ☐ Abnormal | ☐ Not done | U/L |

### JDCBS - Discharge Form

**Date of discharge (DD/MM/YYYY): _______/________/___________**

#### Reason for Discharge:

☐ Moved to another JDCBS Centre;
if Yes, JDCBS hospital name: _______________________________
Reason moved to another Centre: ☐ Adult care ☐Adolescent care ☐Paediatric care

☐ Moved to another non-JDRG Centre;
if Yes, Hospital name: _______________________________
Consultant (if known): ______________________________
Reason moved to another Centre: ☐ Adult care ☐Adolescent care ☐Paediatric care

☐ Withdrawn
Reason for withdrawal: ____________________________________________________________

☐ Lost to follow up

☐ Death

☐ Change of Diagnosis
New Diagnosis: __________________________________

☐ Other
Reason for withdrawal: ____________________________________________________________

**Consent to long term follow-up even after discharge:** ☐ Yes ☐ No

Patient email address: ___________________________________

Parent email address: ___________________________________

### Supplementary Figure S2

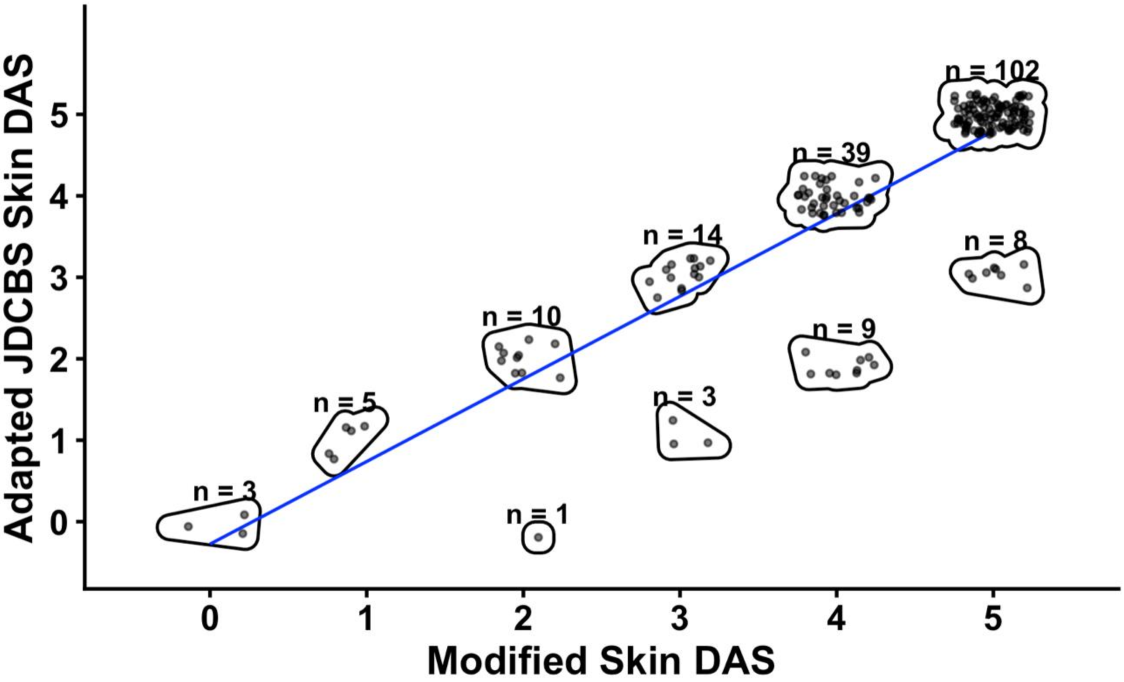

**Supplementary Figure S2. Correlation between the modified Skin Disease Activity Score and the adapted JDCBS skin DAS.** Scatter plot showing paired modified skin DAS [21] and adapted JDCBS skin DAS in prospectively recruited patients with both scores available. Points were jittered to improve visualization of overlapping observations, and clusters indicate groups of observations with the same underlying score combination; the number of observations within each group is shown. The blue line represents a fitted linear regression line. The two scores were strongly correlated (Spearman’s $r = 0.8892$, $P < 0.001$; $n = 194$). DAS, disease activity score

Supplementary Figure S3

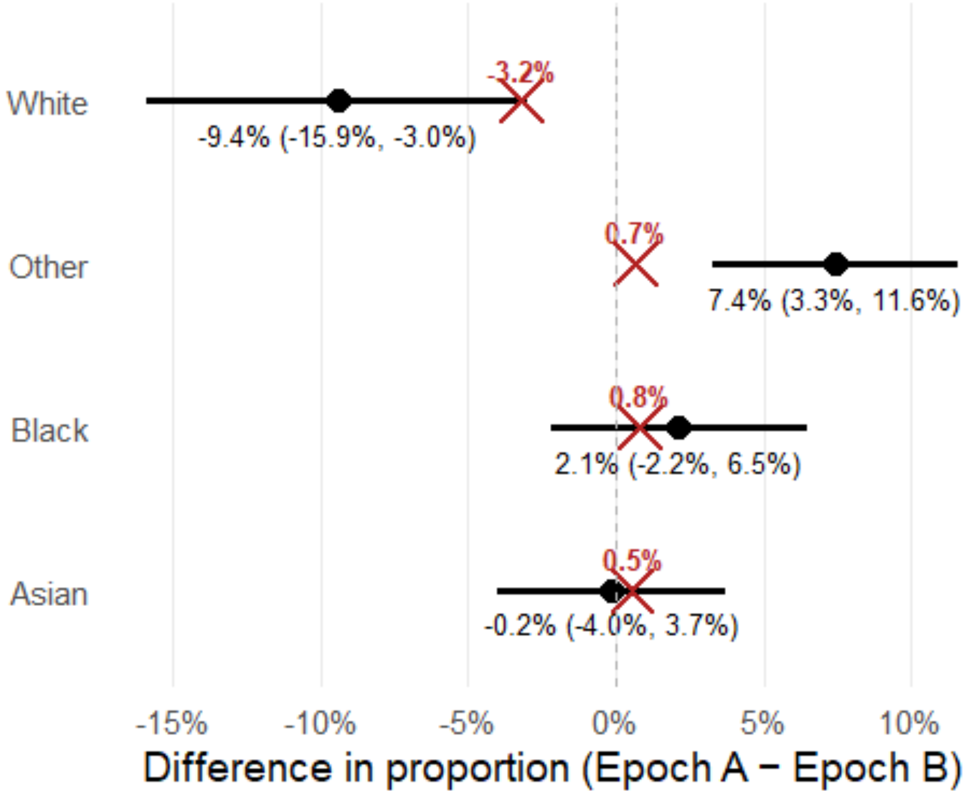

**Supplementary Figure S3.** Changes in ethnicity proportions in JDCBS between 2001–2011 and 2012–2025 (black dots with 95% confidence intervals), compared with changes in ethnicity proportions derived from the Office for National Statistics (ONS) Annual Population Survey (APS). For the APS, mean annual population counts were calculated separately for 2004–2011 and 2012–2025, and the change in ethnicity proportion between these two periods was calculated (red crosses). Epoch A was defined as 2001–2011 for JDCBS and 2004–2011 for the ONS APS, reflecting APS data availability, while Epoch B was defined as 2012–2025 for both datasets.

Supplementary Figure S4

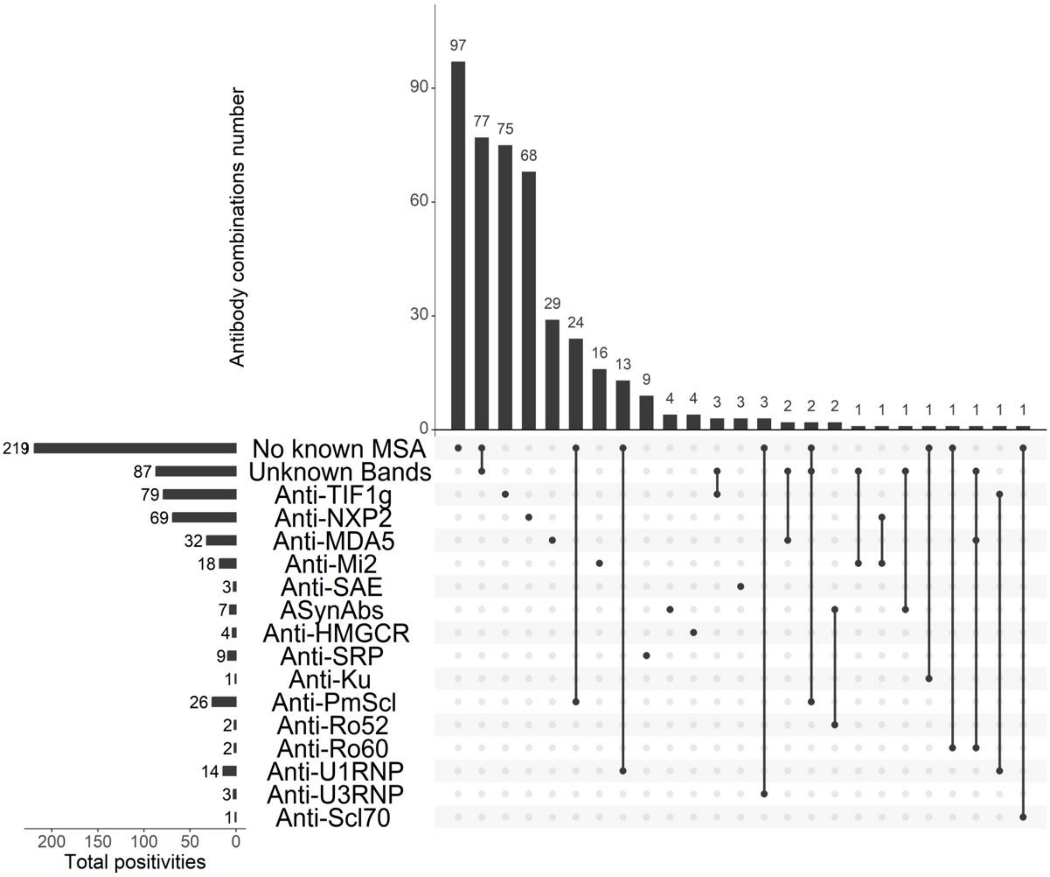

**Supplementary Figure S4. Myositis-specific and myositis-associated autoantibody combinations in patients with juvenile idiopathic inflammatory myopathy who had testing at the University of Bath Serology Service (n=439).** MDA5, anti-melanoma differentiation-associated gene 5; NXP2, anti-nuclear matrix protein 2; TIF1g, anti-transcriptional intermediary factor 1; SAE, anti-small ubiquitin-like modifier activating enzyme; AsynAbs, anti-aminoacyl-tRNA synthetase antibodies (this includes anti-Jo1, PL7, PL12, EJ, KS, OJ, Ha and Zo antibodies); HMGCR, anti-3-hydroxy-3-methylglutaryl-coenzyme A reductase; SRP, anti-signal recognition particle; anti-U1RNP, U1 ribonucleoprotein; U3RNP, anti-U3 ribonucleoprotein, UKB: unknown bands in immuno-precipitation
